# Disease-specific alterations in muscle activity during grasping in psoriatic arthritis and rheumatoid arthritis: an electromyographic study

**DOI:** 10.64898/2026.12.14.26370240

**Authors:** Birte Coppers, Verónica Gracia Ibáñez, Simon Heinrich, Néstor J. Jarque-Bou, Koray Tascilar, Sara Bayat, Arnd Kleyer, Ioanna Minopoulou, Giulia Corte, Filippo Fagni, Verena Schönau, Sigrid Leyendecker, Georg Schett, Anna-Maria Liphardt

## Abstract

**Objectives:** To investigate mechanisms underlying hand function impairment in rheumatoid arthritis (RA) and psoriatic arthritis (PsA) by assessing disease-specific associations between muscle activity, grip strength and inflammation.

**Methods:** In this cross-sectional study, adults with RA, PsA and controls were assessed for hand inflammation using tender/swollen joint counts and musculoskeletal ultrasonography. Surface electromyography (EMG) (flexor digitorum superficialis, extensor digitorum communis) was recorded during power and precision grasps. EMG variables comprised amplitude, waveform properties and flexor–extensor co-contraction. Linear mixed-effects models tested group differences and associations between muscle activity, grip strength and inflammation.

**Results:** Among 182 participants (73 PsA, 68 RA, 41 controls), women with PsA and RA had lower grip strength than controls; women with PsA showed lower EMG waveform variability than those with RA or controls. Higher joint inflammation in RA and higher tendon inflammation in PsA were associated with lower grip strength. In controls, higher flexor EMG amplitude was associated with greater grip strength (β=1.4 kPa, 95%CI 0.2 to 2.5), but not in PsA (β=−0.3 kPa, 95%CI −1.4 to 0.8). Only in PsA, higher flexor frequency of signal polarity changes was associated with greater grip strength after inflammation adjustment (β=10.7 kPa, 95%CI 4.1 to 17.4). In RA and PsA, but not in controls, greater flexor-extensor co-contraction was associated with lower grip strength, with this association persisting after inflammation adjustment in PsA (β=−1.7 kPa, 95%CI −3.3 to −0.1).

**Conclusions:** Disease-specific associations between muscle activity and grip strength suggest altered muscle function may contribute to hand impairment beyond inflammation, particularly in PsA.

**What is already known on this topic:**

- Grip strength is impaired in rheumatoid arthritis (RA) and psoriatic arthritis (PsA), and often declines after an initial treatment-related improvement.
- Muscle dysfunction is recognized as a contributor to impaired physical function in inflammatory arthritis, but the underlying mechanisms are poorly understood.

**What this study adds:**

- This study reveals disease-specific alterations in the relationship between forearm muscle activity and grip strength in patients with RA and PsA compared with healthy individiduals that are not fully explained by current hand inflammation.

**How this study might affect research, practice or policy:**

- Our findings support assessing muscle function alongside inflammation when evaluating hand function impairment in RA and PsA.
- This study provides a foundation for further research into the underlying mechanisms of altered muscle function in inflammatory arthritis patients to inform the development of targeted interventions to preserve and restore hand function beyond inflammation control.

## Introduction

Despite efficient control of inflammation, physical function, and particularly hand function, often remains impaired in patients with rheumatoid arthritis (RA) and psoriatic arthritis (PsA)^1–5^. Both conditions are chronic, immune-mediated diseases characterised by inflammation-driven joint and tendon involvement^6^. Treat-to-target strategies are standard of care in inflammatory arthritis to achieve sustained remission or minimal disease activity and have substantially improved clinical outcomes^7^. Although grip strength may initially improve with control of inflammation, age related decline is substantially worse in RA patients compared to healthy individuals^2–4^. Hand function impairments are present in RA and PsA even in the absence of current hand inflammation^5^, and despite low disease activity in RA^2,3^. This suggests that controlling inflammation by pharmacological treatment alone may be insufficient to restore physical function and highlights the need to understand the mechanisms underlying persistent impairment to enable targeted interventions^8,9^.

Hand function serves as an important outcome measure as it reflects general health and disability^10^, which is closely linked to quality of life, independence, and work ability in inflammatory arthritis^11,12^. Thus, alongside controlling inflammation, preserving and restoring hand function is an important treatment goal. Sensitive, disease-specific measures of physical function are needed to identify functional deficits and their underlying mechanisms^1,4^.

The persistence of impaired grip strength despite adequate disease control indicates that functional decline cannot be fully explained by joint pathology alone^8^. The effects of autoimmune-triggered inflammation on joint structures, pain and restricted mobility are well established, and nowadays more attention is directed toward skeletal muscle as a key determinant of force production and motor function^8,13^. While muscle weakness in RA has traditionally been attributed to multifactorial disease-related muscle atrophy^14^, reduced muscle mass alone does not fully explain grip strength deficits^15^. Inflammation contributes to skeletal muscle dysfunction through several interrelated mechanisms, including tumour necrosis factor-mediated impairment of contractile function, promotion of intramuscular fat accumulation, and disruption of mitochondrial function^8,13,16^. Despite the mounting evidence, that patients with PsA experience a decline in hand function comparable to that observed in patients with RA^5,17–19^, the underlying musculoskeletal manifestations contributing to functional impairment in PsA remain poorly understood.

Even fewer studies have investigated the neurophysiological mechanisms underlying muscle activation in inflammatory arthritis, which may contribute to muscle weakness. Surface electromyography (EMG) provides a non-invasive approach to assess muscle activity by capturing the electrical signals generated during motor unit recruitment, reflecting the summed activity of multiple motor units driven by motor neuron firing^20^. Quantitative EMG variables enable the assessment and comparison of different characteristics of muscle activity between individuals and functional tasks^21^. Amplitude-based variables describe the magnitude of muscle activity^20,22^, while waveform-based variables characterise changes in signal amplitude and polarity over time^23,24^. These variables are influenced by motor unit recruitment and discharge behaviour, among other physiological factors, which enables insights into variations in neuromuscular function and force production^22^.

Early EMG and muscle biopsy studies in RA focused on muscle fatigue, stiffness, and myopathic alterations^25^, and an initial study demonstrated altered contraction patterns compared to healthy individuals^26^. Subsequent work found that lower surface EMG median frequency during isometric knee extension is associated with perceived fatigue in RA patients^27^. Further, a previous study demonstrated differences in forearm muscle activity during hand dexterity tasks between patients with RA and healthy individuals, suggesting disease-related alterations in muscle activation patterns^21^. Despite growing evidence of neurologically mediated inflammation and motor nerve damage^28^, which both may contribute to muscle weakness, proprioceptive deficits, numbness and pain^17,19^, neurophysiological studies using surface EMG to assess muscle activation during functional tasks are sparse in PsA. Although RA and PsA may show similarities in joint inflammation, differences in their underlying pathology and patterns of musculoskeletal involvement may contribute to distinct alterations in muscle activity and hand function^5^.

The role of muscle dysfunction as a contributor to impaired physical function in inflammatory arthritis remains a critical knowledge gap. Understanding how different inflammatory diseases affect muscle function is essential to inform both pharmacological and exercise-based interventions that target functional decline. We hypothesize that reduced grip strength in patients with RA and PsA is not solely related to current hand inflammation but also to altered muscle activity. In this cross-sectional analysis, we investigated surface EMG-derived muscle activity during power and precision grasps in RA and PsA patients and healthy individuals, and examined disease-specific associations between hand inflammation, grip strength, and muscle activity across repeated measurements of the two different grasp types.

## Methods

### Study population and design

For this cross-sectional study we recruited patients diagnosed with RA (EULAR criteria^29^) and patients diagnosed with PsA (CASPAR criteria^30^) from the Internal Medicine 3 - Rheumatology and Immunology, Universitätsklinikum Erlangen, Erlangen, Germany. Further, we recruited a group of healthy controls through social networks of the city of Erlangen, Germany. The study protocol was approved by the local ethics committee of the Friedrich-Alexander-Universität (FAU) Erlangen-Nürnberg (ethical approval #357_20B) and participants were included after giving written informed consent. The study was registered in the Deutsches Register Klinischer Studien (registration number: DRKS00032490). Exclusion criteria for all participants were the age below 18, and any current or previous injuries or fractures of the hand or fingers (<5 years). Patients with comorbidities that could influence the morphology or function of the hand and finger joints beyond the effects of their disease were excluded. Healthy controls had no history of past or present condition affecting the musculoskeletal system.

For patients, all clinical and biomechanical measures took place on the day of their quarterly routine clinical visit at the outpatient clinic of the Internal Medicine 3, Universitätsklinikum Erlangen, Erlangen, Germany. Healthy controls had two study appointments within one week: the biomechanical assessment was performed at the motion capture laboratory of the Chair of Applied Dynamics, FAU Erlangen-Nürnberg, Erlangen, Germany, and the clinical examination at the outpatient clinics of the Internal Medicine 3, Universitätsklinikum Erlangen, Erlangen, Germany. Data collection was performed between March and December 2022.

### Clinical anamnesis and assessments

For patients, demographic data (age, sex, height, body mass, menopause status, handedness), pain, reported disease activity (visual analogue scale, VAS) and lifestyle habits (smoking, alcohol intake, physical activity) were retrieved from patient records and were recorded for healthy controls. Additional standard clinical scores, serology and patient-reported outcome measures were also retrieved from medical records and are reported in the first study publication on this data set, focusing on the comparison of clinical and functional outcomes between RA, PsA and controls^5^. The following paragraphs provide a detailed description of further examinations relevant to the current analysis.

Clinical examinations by a trained rheumatologist comprised the following assessment for all participants: standardized tender/swollen joint count (TJC/SJC 78/76, hand joints 15/15), musculoskeletal ultrasonography of both hands (metacarpophalangeal joints 2 to 5, wrist joints, flexor tendons of the five fingers; device: Samsung HS40, Samsung Electronics, Suwon-Shi, South Korea, or Esaote Mylab Twice, Esaote, Genova, Italy). Joints and tendons were scored for Grey-Scale/B-Mode and Power Doppler (0-3) according to the EULAR-OMERACT scoring system^31^. A sum score was applied for all five joints (0-30) and tendons (0-30), as well as an accumulated ultrasound sum score for joints and tendons (0-60). A higher ultrasound score reflects greater inflammatory activity at the hand.

### Biomechanical assessment

#### Data collection

Surface EMG of the flexor digitorum superficialis (hereafter, flexor) and the extensor digitorum communis (hereafter, extensor) was recorded (sampling frequency 1500 Hz, Noraxon Desktop DTS wireless EMG system, Noraxon U.S.A. Inc., Scottsdale, AZ, USA). These two muscles are accessible superficial representatives of the main extrinsic finger flexor and extensor muscle groups involved in grasping and allow the assessment of flexor–extensor co-activation. Following a standardized procedure, the skin was cleaned with ethanol prior to the application of two disposable surface electrodes (circular ø 10 mm, Ambu BlueSensor N, Ambu A/S, Ballerup, Denmark). Electrodes were placed over the muscle belly derived by palpation and aligned with the direction of the muscle fibres^32^ (figure 1 A).

**Figure 1.**
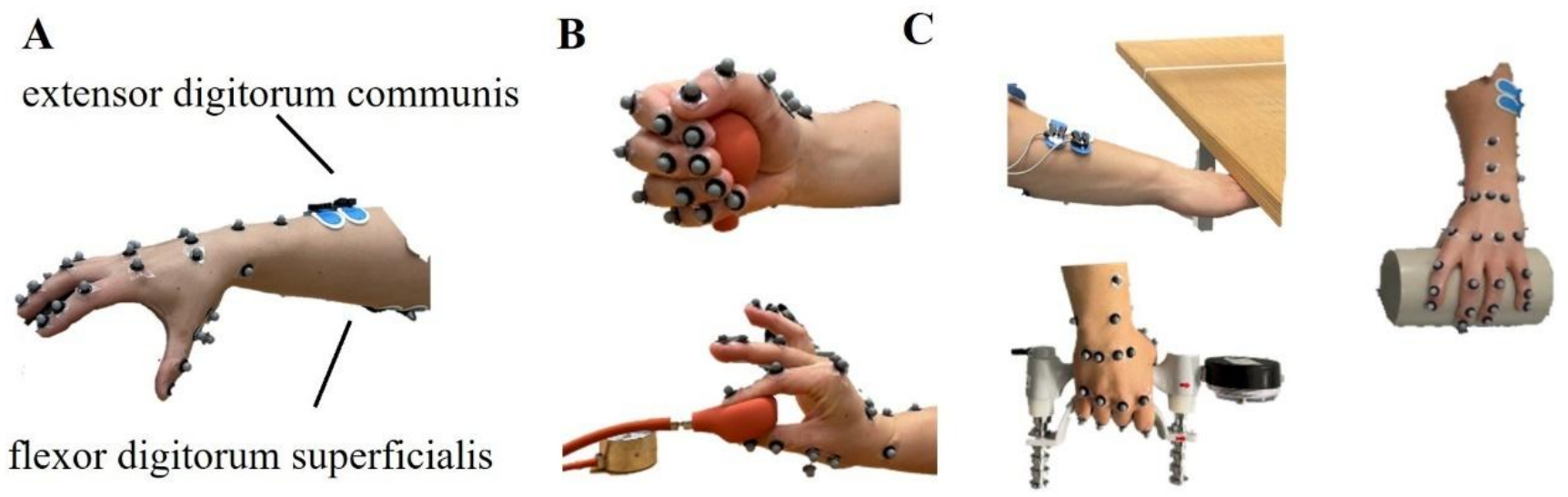
Study set-up and recorded tasks. Simultaneously to the muscle activity recordings, the set-up included the recording of 29 retroreflective markers placed on the palm of the hand. (A) Surface electromyography electrode placement. (B) Power and precision grasp. (C) Force-related tasks used for signal amplitude normalization.

Surface EMG was recorded during all movement tasks. The order of the performed movements was the same for all participants. For this analysis we evaluated two attempts of maximum grip strength during a power and a precision grasp using an analogue vigorimeter (Gebrüder Martin GmbH & Co. KG, Tuttlingen, Germany). Participants were instructed to squeeze the medium-sized rubber ball (ø 45 mm) with the whole hand as forcefully as possible (power grasp, figure 1 B, top), and a smaller rubber ball (ø 40 mm) using a precision grasp (figure 1 B, bottom). The measured pressure (kPa) is hereafter referred to as grip strength. In healthy controls, both hands were assessed, in RA and PsA patient one hand (the subjectively more affected hand or the dominant hand if no clear asymmetry was reported) was measured. Maximum isometric finger extension (figure 1 C, left), maximum isometric grip strength by dynamometer (figure 1 C, bottom), and cylinder grasping (figure 1 C, right) were used to determine the maximum muscle activity for normalization of the surface EMG amplitude.

#### Data post-processing and analysis

Surface EMG recordings of all measurements were post-processed according to an established protocol^33^. First, a fourth-order bandpass filter between (25-500 Hz) was applied, and the filtered signal was used for the calculation of waveform-based variables. Subsequently, the signal was rectified, processed using a fourth-order low-pass filter at 8 Hz, and smoothed using Gaussian filtering. The peak surface EMG amplitude during all force-related tasks (figure 1) was identified using a 30-ms sliding window and then used for normalization of amplitude-based variables^34^.

For the power and precision grasp tasks, the maximum surface EMG amplitude during task performance was determined. Subsequently, all amplitude peaks exceeding 50% of the maximum amplitude were identified. The time interval between the first and last occurrence of a signal exceeding this threshold (supplementary material 1) was extracted for both the flexor and extensor muscles separately and used for further analysis^35^.

The post-processing pipeline included several steps to assess EMG signal quality, as partial electrode or cable detachment may have compromised signal validity. EMG signals were classified as potentially invalid if (1) no more than ten peaks were detected in the raw signal, indicating insufficient signal variation, or (2) fewer than three peaks reaching at least 20% of the maximum amplitude were detected in the normalized signal, indicating insufficient modulation of muscle activity. The latter criterion reflected the expected modulation of muscle activity during the transition from rest to grasping and force generation. All signals were visually inspected, and those confirmed as invalid were excluded.

Waveform variables were calculated from the band-pass filtered surface EMG signal and normalized to the duration of the analysed signal to account for differences in signal duration between participants. These included:

*(1) New Zero Crossing*^35^ *(NZC/0.1 s),* expressed as the number of zero crossings per 0.1 s which quantifies the frequency of changes in signal polarity, reflecting frequency-related characteristics of the EMG waveform.
*(2) Enhanced Wavelength*^35^ *(EWL) (mV/ms),* quantifies the cumulative change in signal amplitude between consecutive samples and thereby describes the variability of the surface EMG waveform over time. Amplitude-based variables were derived from the normalized surface EMG signal and expressed as a percentage of the maximum amplitude. These included:
*(3) Root mean square*^36^ *(RMS) (% max),* quantifies the relative magnitude of the muscle activity based on the squared amplitude.
*(4) Enhanced mean absolute value*^35^ *(EMAV) (% max),* quantifies the relative magnitude of the muscle activity based on the weighted averaged amplitude of the signal.
*(5) Co-Contraction Index*^37^ *(CCI),* quantifies the relative overlap of flexor and extensor muscle activity based on their EMG amplitudes. Values range from 0 to 1, with higher values indicating greater simultaneous activity of both muscles relative to their combined activity.
*(6) Duration (50% max peak activity) (s),* quantifies the time interval between the first and last threshold crossings at 50% of maximum task-related EMG amplitude.

A detailed description of the calculation of the included variables is provided in supplementary material 2. All analyses were performed using MATLAB (R2020b, The MathWorks, Inc., Natick, MA, USA).

### Statistical analysis

Participant characteristics and clinical scores are summarized by group and sex. Continuous variables are presented as means and standard deviation (SD), and categorical variables as counts and percentages. Group comparisons were performed using the Kruskal–Wallis rank-sum test for continuous variables and the Pearson Chi-squared test or Fisher’s exact test, for categorical variables.

Participants were included in the analysis if at least one valid grip strength measurement with a corresponding valid EMG signal was available. EMG recordings classified as invalid during signal quality assessment were treated as missing, while the remaining valid measurements of the respective participant were retained. Complete-case analyses were performed for each regression model.

Linear mixed-effects models were used to investigate group differences in EMG-derived variables and grip strength. For each grasp type (power and precision), the attempt yielding the highest grip strength among those with a corresponding valid EMG signal was included. Outcomes were analysed separately by grasp type, muscle (flexor and extensor), and sex, with diagnosis as the main fixed effect, age (per 10-year increase) and hand dominance as covariates. Participant ID was included as a random intercept to account for repeated measures within a person. Additional models were adjusted for BMI to control for possible confounding of the EMG-derived variables due to different body masses of the individuals^38^. Pairwise group contrasts (controls vs PsA, controls vs RA, and RA vs PsA) are presented as estimated mean differences with 95% confidence intervals (CI). Estimated marginal means and unadjusted means (95% CI) were calculated for each group, grasp type, muscle, and sex.

Associations between hand inflammation and grip strength were assessed using separate linear mixed-effects models with grip strength as the dependent variable, clinical inflammation scores (ultrasound scores and tender/swollen joint counts of the hands) as the main fixed effects, and interactions between inflammation scores and diagnosis (RA, PsA). Age, sex, hand dominance, and grasp type were included as covariates, with participant ID as a random intercept. Results are presented as estimated changes in grip strength (95% CI) per one-unit increase in the respective inflammation score.

Associations between EMG-derived variables and grip strength were assessed using separate linear mixed-effects models including both attempts per grasp type as repeated observations. Each EMG-derived variable (RMS, EMAV, EWL, NZC and CCI) was analysed separately, including an interaction with diagnosis. Models were fitted separately for flexor and extensor muscles, except for CCI, which was derived from both muscles. Age, sex, hand dominance, and grasp type were included as covariates, and participant ID as a random intercept. Additional models were adjusted for BMI, followed by separate adjustments for BMI combined with either the ultrasound sum score or joint count sum score. Inflammation-adjusted models included only patients with RA or PsA. Results are presented as estimated changes in grip strength (95% CI) per 10-unit increase in RMS, EMAV, EWL, and NZC, or per 0.1-unit increase in centred CCI. These increments were selected based on the observed distributions to facilitate interpretation.

Model assumptions were assessed by inspecting quantile–quantile plots of residuals and residuals versus fitted values. Duration and CCI were log-transformed for group comparisons based on these assessments. Statistical significance was defined as p<0.05, without adjustment for multiple testing due to the exploratory study design. Analyses were performed using R (version 4.4.0; R Foundation for Statistical Computing, Vienna, Austria) and RStudio (version 2026.04.0+526; Posit Software, PBC, Boston, MA, USA).

## Results

### Study population and clinical characteristics

For this study 233 participants were recruited and 182 participants were included in this analysis: 73 PsA patients, 68 RA patients, and 41 healthy controls. A detailed flow chart outlining exclusion criteria is provided in supplementary material 3. Participant characteristics stratified by sex are presented in table 1, with additional clinical characteristics reported in supplementary material 4. The patient groups generally showed low to moderate disease activity (table 1). Current hand inflammation, assessed by ultrasound and/or tender/swollen joint counts of the measured hand, was present in 54% (n=45) of women and 36% (n=21) of men with RA or PsA. Single joint count and ultrasound scores are presented in supplementary material 5. The number of participants with missing data for each variable of interest is provided in supplementary material 6.

**Table 1.**
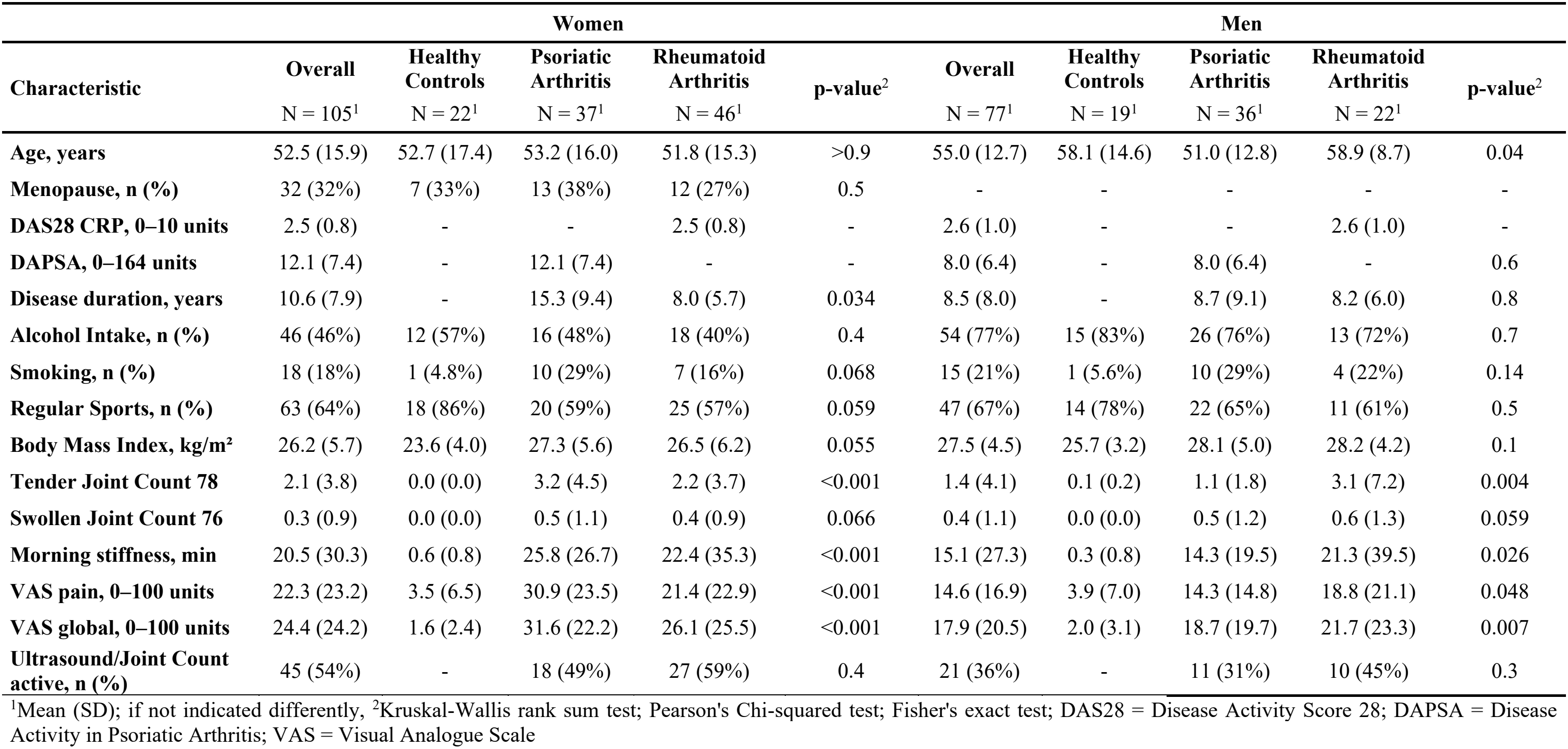
Participants characteristics by group and sex.

|  | **Women** |  |  |  |  | **Men** |  |  |  |  |
| **Characteristic** | **Overall** | **Healthy Controls** | **Psoriatic Arthritis** | **Rheumatoid Arthritis** | **p-value**<sup>2</sup> | **Overall** | **Healthy Controls** | **Psoriatic Arthritis** | **Rheumatoid Arthritis** | **p-value**<sup>2</sup> |
|  | N = 105<sup>1</sup> | N = 22<sup>1</sup> | N = 37<sup>1</sup> | N = 46<sup>1</sup> |  | N = 77<sup>1</sup> | N = 19<sup>1</sup> | N = 36<sup>1</sup> | N = 22<sup>1</sup> |  |
|---|---|---|---|---|---|---|---|---|---|---|
| **Age, years** | 52.5 (15.9) | 52.7 (17.4) | 53.2 (16.0) | 51.8 (15.3) | >0.9 | 55.0 (12.7) | 58.1 (14.6) | 51.0 (12.8) | 58.9 (8.7) | 0.04 |
| **Menopause, n (%)** | 32 (32%) | 7 (33%) | 13 (38%) | 12 (27%) | 0.5 | - | - | - | - | - |
| **DAS28 CRP, 0–10 units** | 2.5 (0.8) | - | - | 2.5 (0.8) | - | 2.6 (1.0) | - | - | 2.6 (1.0) | - |
| **DAPSA, 0–164 units** | 12.1 (7.4) | - | 12.1 (7.4) | - | - | 8.0 (6.4) | - | 8.0 (6.4) | - | 0.6 |
| **Disease duration, years** | 10.6 (7.9) | - | 15.3 (9.4) | 8.0 (5.7) | 0.034 | 8.5 (8.0) | - | 8.7 (9.1) | 8.2 (6.0) | 0.8 |
| **Alcohol Intake, n (%)** | 46 (46%) | 12 (57%) | 16 (48%) | 18 (40%) | 0.4 | 54 (77%) | 15 (83%) | 26 (76%) | 13 (72%) | 0.7 |
| **Smoking, n (%)** | 18 (18%) | 1 (4.8%) | 10 (29%) | 7 (16%) | 0.068 | 15 (21%) | 1 (5.6%) | 10 (29%) | 4 (22%) | 0.14 |
| **Regular Sports, n (%)** | 63 (64%) | 18 (86%) | 20 (59%) | 25 (57%) | 0.059 | 47 (67%) | 14 (78%) | 22 (65%) | 11 (61%) | 0.5 |
| **Body Mass Index, kg/m²** | 26.2 (5.7) | 23.6 (4.0) | 27.3 (5.6) | 26.5 (6.2) | 0.055 | 27.5 (4.5) | 25.7 (3.2) | 28.1 (5.0) | 28.2 (4.2) | 0.1 |
| **Tender Joint Count 78** | 2.1 (3.8) | 0.0 (0.0) | 3.2 (4.5) | 2.2 (3.7) | <0.001 | 1.4 (4.1) | 0.1 (0.2) | 1.1 (1.8) | 3.1 (7.2) | 0.004 |
| **Swollen Joint Count 76** | 0.3 (0.9) | 0.0 (0.0) | 0.5 (1.1) | 0.4 (0.9) | 0.066 | 0.4 (1.1) | 0.0 (0.0) | 0.5 (1.2) | 0.6 (1.3) | 0.059 |
| **Morning stiffness, min** | 20.5 (30.3) | 0.6 (0.8) | 25.8 (26.7) | 22.4 (35.3) | <0.001 | 15.1 (27.3) | 0.3 (0.8) | 14.3 (19.5) | 21.3 (39.5) | 0.026 |
| **VAS pain, 0–100 units** | 22.3 (23.2) | 3.5 (6.5) | 30.9 (23.5) | 21.4 (22.9) | <0.001 | 14.6 (16.9) | 3.9 (7.0) | 14.3 (14.8) | 18.8 (21.1) | 0.048 |
| **VAS global, 0–100 units** | 24.4 (24.2) | 1.6 (2.4) | 31.6 (22.2) | 26.1 (25.5) | <0.001 | 17.9 (20.5) | 2.0 (3.1) | 18.7 (19.7) | 21.7 (23.3) | 0.007 |
| **Ultrasound/Joint Count active, n (%)** | 45 (54%) | - | 18 (49%) | 27 (59%) | 0.4 | 21 (36%) | - | 11 (31%) | 10 (45%) | 0.3 |

<sup>1</sup>Mean (SD); if not indicated differently, <sup>2</sup>Kruskal-Wallis rank sum test; Pearson's Chi-squared test; Fisher's exact test; DAS28 = Disease Activity Score 28; DAPSA = Disease Activity in Psoriatic Arthritis; VAS = Visual Analogue Scale

### Group comparison of muscle activity and grip strength

BMI-adjusted group comparisons are presented in figure 2 and table 2, with the main-model results additionally shown in figure 2. The number of participants included for each grasp type, trial and hand, as well as the number of missing values for each variable of interest, are provided in supplementary material 7. Unadjusted group means (95% CI) are provided in supplementary material 8.

**Figure 2.**
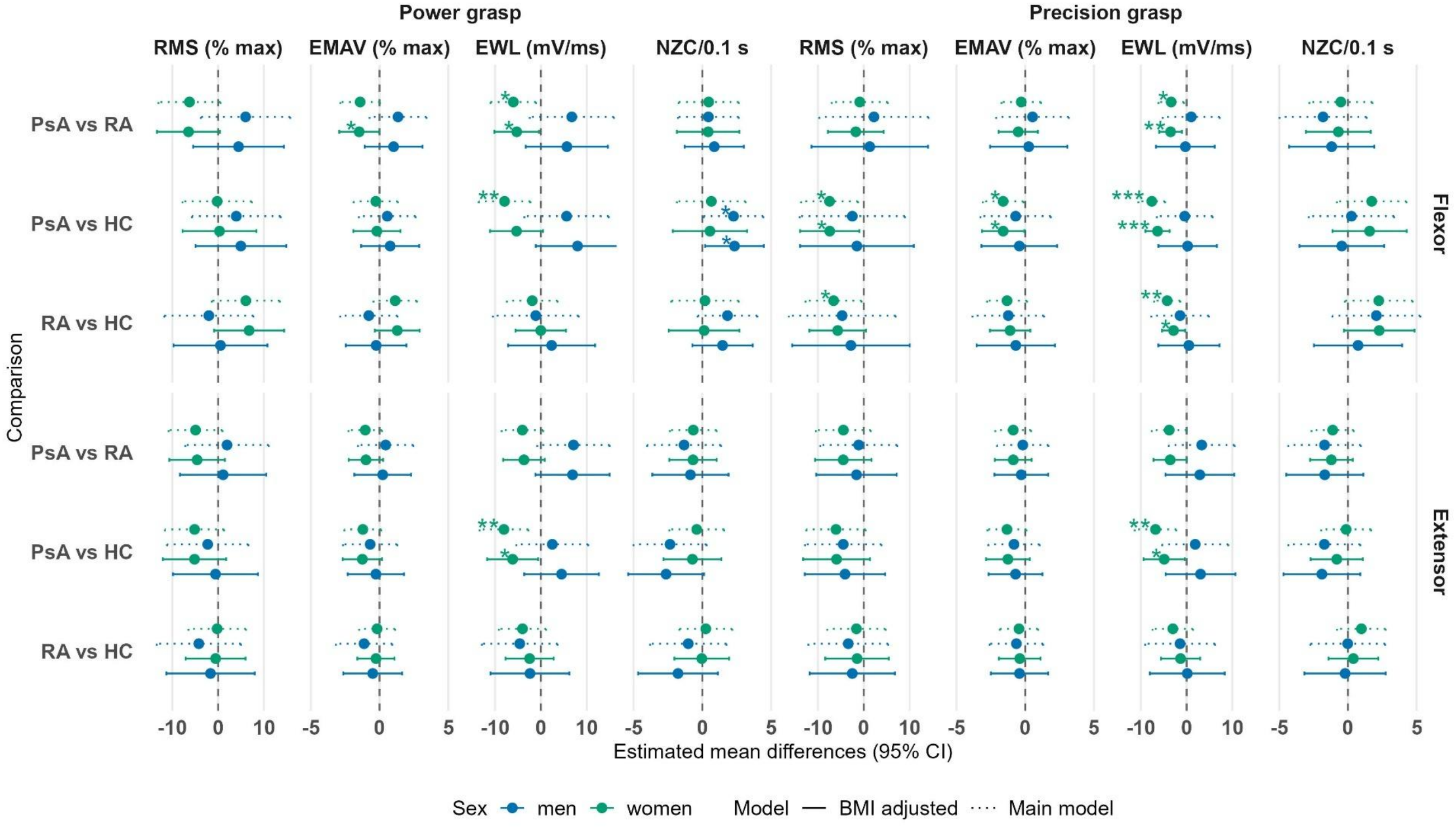
Estimated mean differences (95% confidence intervals) in surface electromyography (EMG)-derived variables between groups, stratified by grasp type, muscle and sex. Variables include root mean square (RMS), enhanced mean absolute value (EMAV), enhanced wavelength (EWL) and new zero crossings (NZC). Estimates are shown for the main and BMI-adjusted linear mixed-effects models. Asterisks indicate statistically significant between-group differences (*p<0.05, **p<0.01, ***p<0.001). Rheumatoid arthritis (RA), psoriatic arthritis (PsA), healthy controls (HC).

**Table 2.**
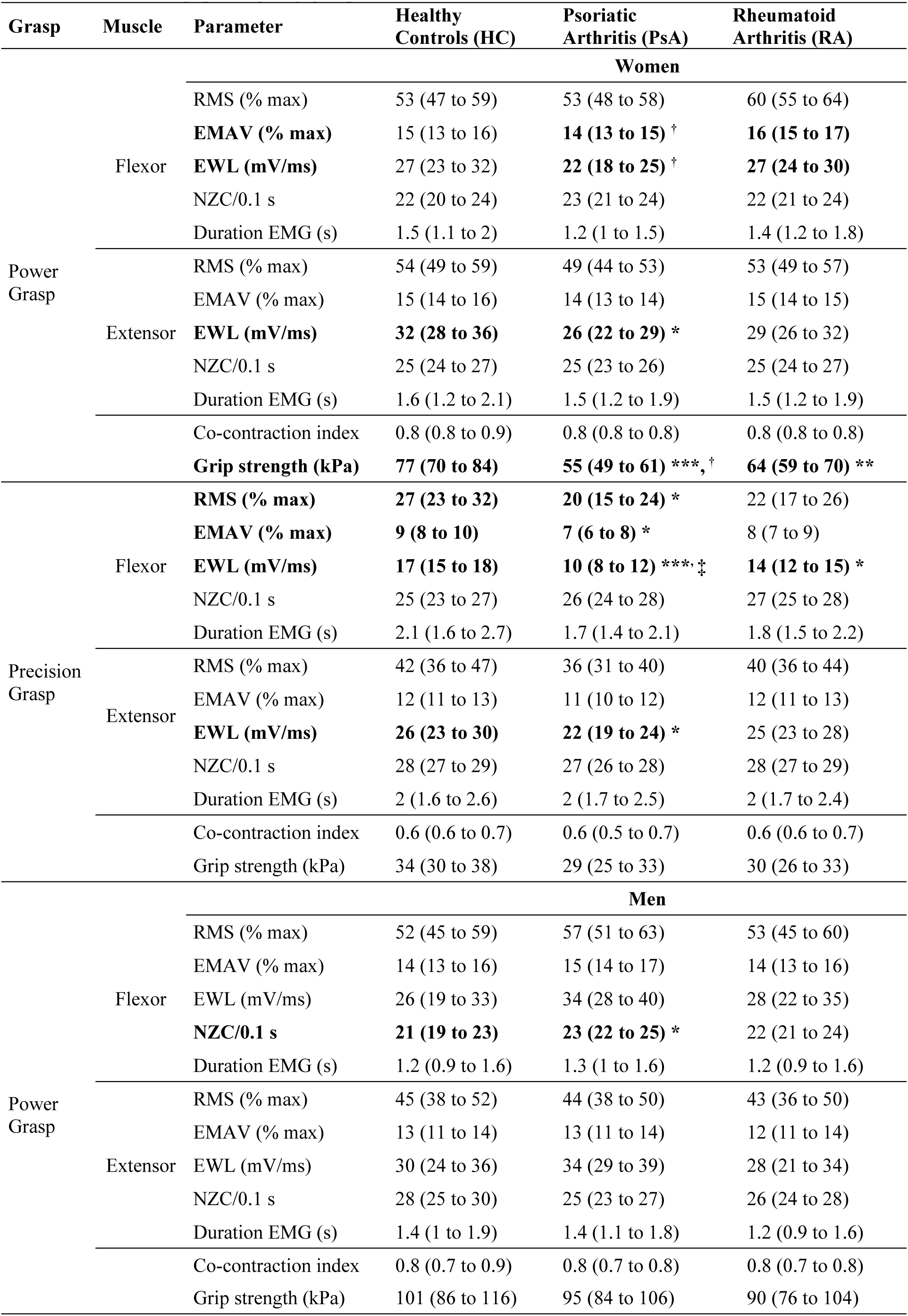
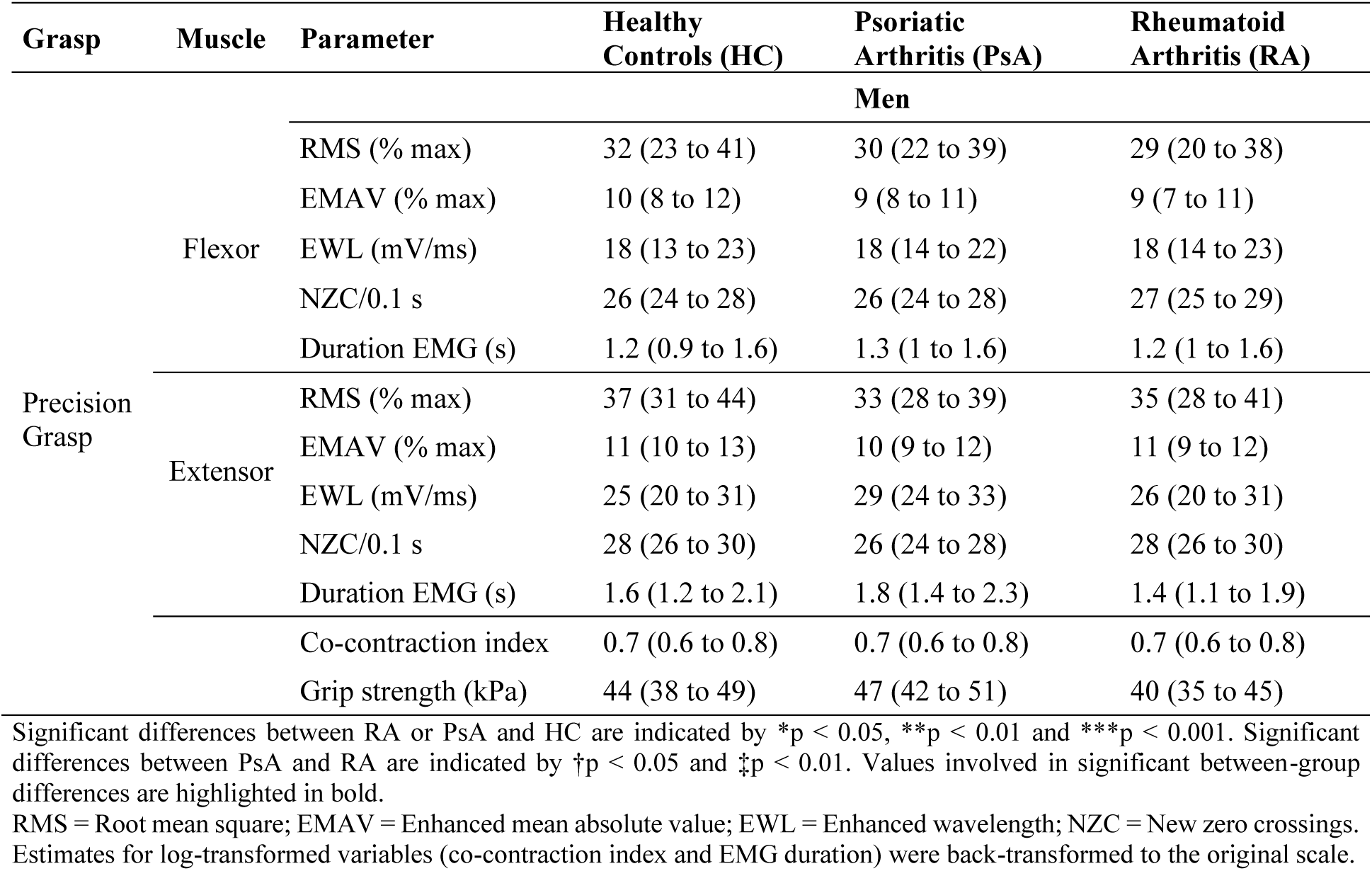
Estimated marginal means (95% Confidence Interval) of BMI adjusted model for electromyography-derived variables and grip strength by group and sex.

| **Grasp** | **Muscle** | **Parameter** | **Healthy Controls (HC)** | **Psoriatic Arthritis (PsA)** | **Rheumatoid Arthritis (RA)** |
|---|---|---|---|---|---|
|  |  |  | **Women** |  |  |
| Power Grasp | Flexor | RMS (% max) | 53 (47 to 59) | 53 (48 to 58) | 60 (55 to 64) |
|  |  | **EMAV (% max)** | 15 (13 to 16) | **14 (13 to 15)** <sup>†</sup> | **16 (15 to 17)** |
|  |  | **EWL (mV/ms)** | 27 (23 to 32) | **22 (18 to 25)** <sup>†</sup> | **27 (24 to 30)** |
|  |  | NZC/0.1 s | 22 (20 to 24) | 23 (21 to 24) | 22 (21 to 24) |
|  |  | Duration EMG (s) | 1.5 (1.1 to 2) | 1.2 (1 to 1.5) | 1.4 (1.2 to 1.8) |
|  | Extensor | RMS (% max) | 54 (49 to 59) | 49 (44 to 53) | 53 (49 to 57) |
|  |  | EMAV (% max) | 15 (14 to 16) | 14 (13 to 14) | 15 (14 to 15) |
|  |  | **EWL (mV/ms)** | **32 (28 to 36)** | **26 (22 to 29) \*** | 29 (26 to 32) |
|  |  | NZC/0.1 s | 25 (24 to 27) | 25 (23 to 26) | 25 (24 to 27) |
|  |  | Duration EMG (s) | 1.6 (1.2 to 2.1) | 1.5 (1.2 to 1.9) | 1.5 (1.2 to 1.9) |
|  |  | Co-contraction index | 0.8 (0.8 to 0.9) | 0.8 (0.8 to 0.8) | 0.8 (0.8 to 0.8) |
|  |  | **Grip strength (kPa)** | **77 (70 to 84)** | **55 (49 to 61) \*\*\*,** <sup>†</sup> | **64 (59 to 70) \*\*** |
| Precision Grasp | Flexor | **RMS (% max)** | **27 (23 to 32)** | **20 (15 to 24) \*** | 22 (17 to 26) |
|  |  | **EMAV (% max)** | **9 (8 to 10)** | **7 (6 to 8) \*** | 8 (7 to 9) |
|  |  | **EWL (mV/ms)** | **17 (15 to 18)** | **10 (8 to 12) \*\*\*<sup>,</sup> ‡** | **14 (12 to 15) \*** |
|  |  | NZC/0.1 s | 25 (23 to 27) | 26 (24 to 28) | 27 (25 to 28) |
|  |  | Duration EMG (s) | 2.1 (1.6 to 2.7) | 1.7 (1.4 to 2.1) | 1.8 (1.5 to 2.2) |
|  | Extensor | RMS (% max) | 42 (36 to 47) | 36 (31 to 40) | 40 (36 to 44) |
|  |  | EMAV (% max) | 12 (11 to 13) | 11 (10 to 12) | 12 (11 to 13) |
|  |  | **EWL (mV/ms)** | **26 (23 to 30)** | **22 (19 to 24) \*** | 25 (23 to 28) |
|  |  | NZC/0.1 s | 28 (27 to 29) | 27 (26 to 28) | 28 (27 to 29) |
|  |  | Duration EMG (s) | 2 (1.6 to 2.6) | 2 (1.7 to 2.5) | 2 (1.7 to 2.4) |
|  |  | Co-contraction index | 0.6 (0.6 to 0.7) | 0.6 (0.5 to 0.7) | 0.6 (0.6 to 0.7) |
|  |  | Grip strength (kPa) | 34 (30 to 38) | 29 (25 to 33) | 30 (26 to 33) |
|  |  |  | **Men** |  |  |
| Power Grasp | Flexor | RMS (% max) | 52 (45 to 59) | 57 (51 to 63) | 53 (45 to 60) |
|  |  | EMAV (% max) | 14 (13 to 16) | 15 (14 to 17) | 14 (13 to 16) |
|  |  | EWL (mV/ms) | 26 (19 to 33) | 34 (28 to 40) | 28 (22 to 35) |
|  |  | **NZC/0.1 s** | **21 (19 to 23)** | **23 (22 to 25) \*** | 22 (21 to 24) |
|  |  | Duration EMG (s) | 1.2 (0.9 to 1.6) | 1.3 (1 to 1.6) | 1.2 (0.9 to 1.6) |
|  | Extensor | RMS (% max) | 45 (38 to 52) | 44 (38 to 50) | 43 (36 to 50) |
|  |  | EMAV (% max) | 13 (11 to 14) | 13 (11 to 14) | 12 (11 to 14) |
|  |  | EWL (mV/ms) | 30 (24 to 36) | 34 (29 to 39) | 28 (21 to 34) |
|  |  | NZC/0.1 s | 28 (25 to 30) | 25 (23 to 27) | 26 (24 to 28) |
|  |  | Duration EMG (s) | 1.4 (1 to 1.9) | 1.4 (1.1 to 1.8) | 1.2 (0.9 to 1.6) |
|  |  | Co-contraction index | 0.8 (0.7 to 0.9) | 0.8 (0.7 to 0.8) | 0.8 (0.7 to 0.8) |
|  |  | Grip strength (kPa) | 101 (86 to 116) | 95 (84 to 106) | 90 (76 to 104) |
| **Grasp** | **Muscle** | **Parameter** | **Healthy Controls (HC)** | **Psoriatic Arthritis (PsA)** | **Rheumatoid Arthritis (RA)** |
|  |  |  |  | **Men** |  |
| Precision Grasp | Flexor | RMS (% max) | 32 (23 to 41) | 30 (22 to 39) | 29 (20 to 38) |
|  |  | EMAV (% max) | 10 (8 to 12) | 9 (8 to 11) | 9 (7 to 11) |
|  |  | EWL (mV/ms) | 18 (13 to 23) | 18 (14 to 22) | 18 (14 to 23) |
|  |  | NZC/0.1 s | 26 (24 to 28) | 26 (24 to 28) | 27 (25 to 29) |
|  |  | Duration EMG (s) | 1.2 (0.9 to 1.6) | 1.3 (1 to 1.6) | 1.2 (1 to 1.6) |
|  | Extensor | RMS (% max) | 37 (31 to 44) | 33 (28 to 39) | 35 (28 to 41) |
|  |  | EMAV (% max) | 11 (10 to 13) | 10 (9 to 12) | 11 (9 to 12) |
|  |  | EWL (mV/ms) | 25 (20 to 31) | 29 (24 to 33) | 26 (20 to 31) |
|  |  | NZC/0.1 s | 28 (26 to 30) | 26 (24 to 28) | 28 (26 to 30) |
|  |  | Duration EMG (s) | 1.6 (1.2 to 2.1) | 1.8 (1.4 to 2.3) | 1.4 (1.1 to 1.9) |
|  |  | Co-contraction index | 0.7 (0.6 to 0.8) | 0.7 (0.6 to 0.8) | 0.7 (0.6 to 0.8) |
|  |  | Grip strength (kPa) | 44 (38 to 49) | 47 (42 to 51) | 40 (35 to 45) |

Significant differences between RA or PsA and HC are indicated by \*p < 0.05, \*\*p < 0.01 and \*\*\*p < 0.001. Significant differences between PsA and RA are indicated by †p < 0.05 and ‡p < 0.01. Values involved in significant between-group differences are highlighted in bold.
RMS = Root mean square; EMAV = Enhanced mean absolute value; EWL = Enhanced wavelength; NZC = New zero crossings. Estimates for log-transformed variables (co-contraction index and EMG duration) were back-transformed to the original scale.

For the power grasp, women with PsA showed lower grip strength compared to controls (estimated mean difference −22.2 kPa, 95% CI −31.4 to −13.1; p<0.001) and women with RA (−9.3 kPa, 95% CI −17.1 to −1.5; p=0.020). Grip strength was also lower in women with RA than controls (−12.9 kPa, 95% CI −21.6 to −4.3; p=0.004; table 2). Women with PsA showed lower relative flexor muscle activity (EMAV) compared to women with RA during the power grasp (p=0.046) and lower relative flexor muscle activity (RMS and EMAV) than controls during the precision grasp (p=0.025 and p=0.042, respectively; table 2). Differences in EMG waveform variability (EWL) were most pronounced for the precision grasp, with lower flexor waveform variability in women with PsA compared with controls (−6.3 mV/ms, 95% CI −9.0 to −3.7; p<0.001) and RA (−3.5 mV/ms, 95% CI −6.0 to −1.0; p=0.006). Women with RA also showed lower flexor waveform variability than controls during the precision grasp (p=0.028), while women with PsA showed lower flexor waveform variability than women with RA during the power grasp (p=0.033). Lower extensor waveform variability was also observed in women with PsA compared with controls during both grasp types (figure 2, table 2). In men, no statistically significant differences in grip strength between patients and controls were detected. The only detected difference in EMG-derived variables was a higher frequency of changes in signal polarity (NZC) of the flexor muscle in PsA compared with controls during the power grasp (estimated mean difference 2.3 per 0.1 s, 95% CI 0.2 to 4.5; p=0.032; figure 2, table 2).

### Associations of hand inflammation and grip strength

All associations reported below were estimated using the main model adjusted for age, sex, hand dominance, and grasp type, unless otherwise specified. In patients with PsA, higher tendon Doppler and B-Mode scores were associated with lower grip strength (β=−8.7 kPa, 95% CI −14.4 to −3.1, p=0.003; and β=−9.4 kPa, 95% CI −15.8 to −3.0, p=0.004, respectively; figure 3). Each additional swollen and tender hand joint was associated with lower grip strength (β=−7.2 kPa, 95% CI −13.3 to −1.1, p=0.021; and β=−3.2 kPa, 95% CI −5.7 to −0.6 p=0.015, respectively, figure 3).

**Figure 3.**
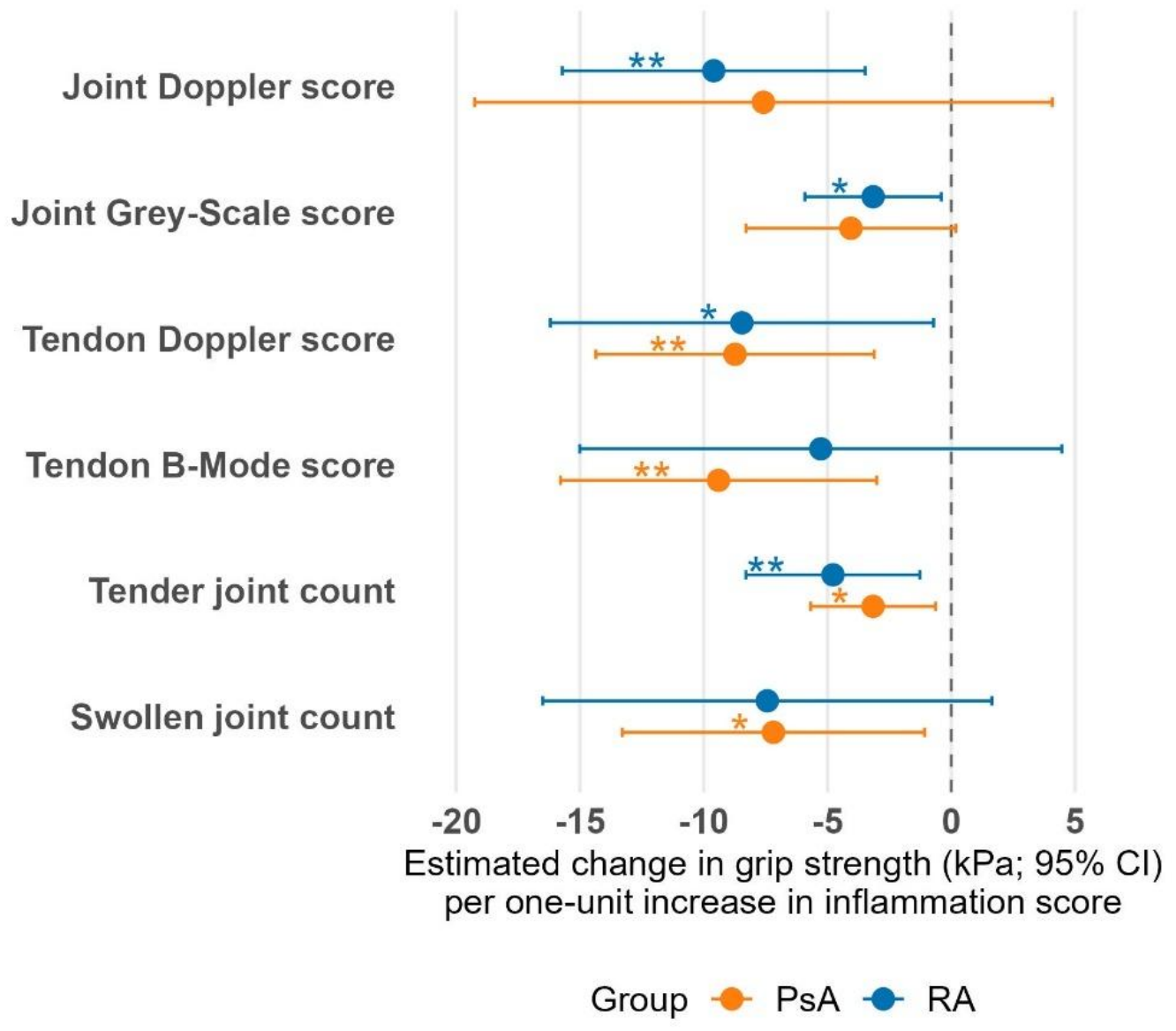
Associations between hand inflammation scores and grip strength in rheumatoid arthritis (RA) and psoriatic arthritis (PsA). Points represent estimated changes in grip strength (kPa) per one-unit increase in the respective hand inflammation score. Asterisks in the respective group colours indicate within-group statistical significance (*p<0.05, **p<0.01, ***p<0.001).

In patients with RA, higher joint Doppler and Grey-Scale scores were associated with lower grip strength (β=−9.6 kPa, 95% CI −15.7 to −3.5, p=0.002; and β=−3.2 kPa, 95% CI −5.9 to −0.4, p=0.025, respectively). Further, higher tendon Doppler scores (β=−8.5 kPa, 95% CI −16.2 to −0.7, p=0.033) and tender joint counts (β=−4.8 kPa, 95% CI −8.3 to −1.3, p=0.008) were associated with lower grip strength (figure 3).

### Associations of muscle activity and grip strength

The main model includes adjustments for age, sex, hand dominance, and grasp type. In healthy controls, higher relative muscle activity (EMG amplitude, RMS and EMAV) of both flexor and extensor muscles was associated with higher grip strength in the main and BMI-adjusted models (figure 4, table 3). For the flexor muscle, this association differed between healthy controls (RMS, β=1.4 kPa, 95% CI 0.2 to 2.5) and patients with PsA (RMS, β=−0.3 kPa, 95% CI −1.4 to 0.8; interaction p=0.045, BMI-adjusted model). After adjustment for hand inflammation, associations between relative muscle activity (RMS and EMAV) and grip strength shifted towards positive estimates in both patient groups, with statistically significant associations observed for the extensor muscle in RA (RMS and EMAV, both inflammation-adjusted models, p<0.05) and for the flexor muscle in RA in the BMI + joint count-adjusted model (RMS, p=0.047) (figure 4, table 3).

**Figure 4.**
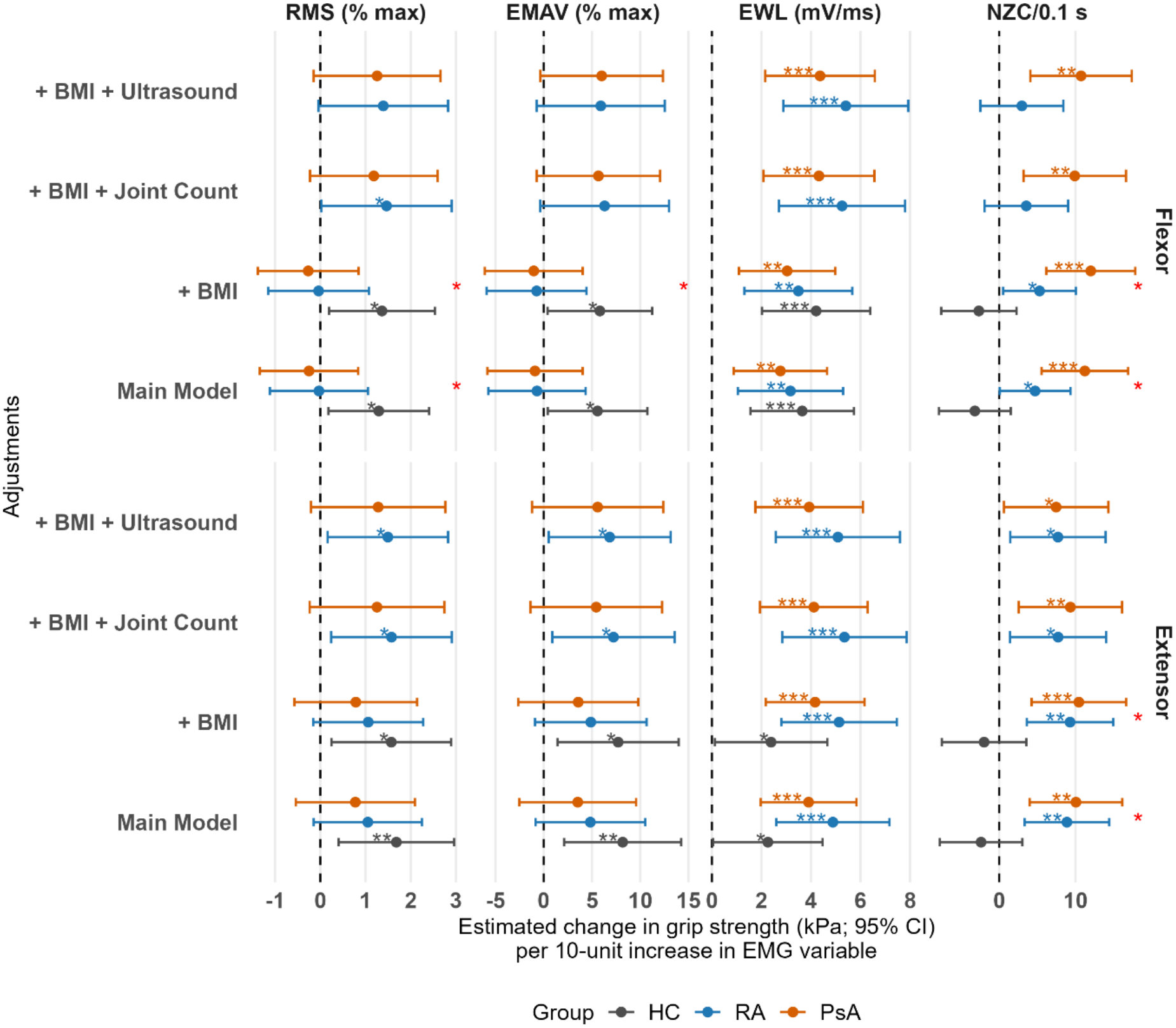
Estimated changes in grip strength (95% confidence intervals) per 10-unit increase in surface electromyography (EMG)-derived variables, stratified by group and muscle. Variables include root mean square (RMS), enhanced mean absolute value (EMAV), enhanced wavelength (EWL) and new zero crossings (NZC). Estimates are shown for the main, BMI-adjusted, and additionally hand inflammation-adjusted linear mixed-effects models. Asterisks in the respective group colours indicate statistically significant within-group associations (*p<0.05, **p<0.01, ***p<0.001). Red asterisks indicate statistically significant differences in the association between the respective EMG-derived variables and grip strength across diagnostic groups (diagnosis × EMG-variable interactions p<0.05). Rheumatoid arthritis (RA), psoriatic arthritis (PsA), healthy controls (HC).

**Table 3.** Estimated change in grip strength (95% confidence interval) per 10-unit increase in RMS, EMAV, EWL and NZC, and per 0.1-unit increase in CCI, by diagnostic group, muscle and model.

| **EMG-derived parameter** | **Model** | **Healthy Controls (HC)** | **Psoriatic Arthritis (PsA)** | **Rheumatoid Arthritis (RA)** | **p-value HC** | **p-value PsA** | **p-value RA** |
|---|---|---|---|---|---|---|---|
|  | **Flexor** |  |  |  |  |  |  |
| **Root Mean Square (RMS)** | Main model | **1.3<br>(0.2 to 2.4)** | -0.3<br>(-1.3 to 0.8) | 0<br>(-1.1 to 1.1) | **0.023** | 0.651 | 0.956 |
|  | BMI | **1.4<br>(0.2 to 2.5)** | -0.3<br>(-1.4 to 0.8) | 0<br>(-1.2 to 1.1) | **0.023** | 0.638 | 0.946 |
|  | BMI + Joint Count |  | 1.2<br>(-0.2 to 2.6) | **1.5<br>(0 to 2.9)** |  | 0.100 | **0.047** |
|  | BMI + Ultrasound |  | 1.3<br>(-0.1 to 2.7) | 1.4<br>(0 to 2.8) |  | 0.079 | 0.057 |
| **Enhanced Mean Absolute Value (EMAV)** | Main model | **5.6<br>(0.4 to 10.7)** | -0.9<br>(-5.8 to 4) | -0.7<br>(-5.7 to 4.3) | **0.034** | 0.718 | 0.786 |
|  | BMI | **5.8<br>(0.4 to 11.2)** | -1<br>(-6.1 to 4) | -0.7<br>(-5.9 to 4.4) | **0.036** | 0.689 | 0.779 |
|  | BMI + Joint Count |  | 5.7<br>(-0.7 to 12.1) | 6.3<br>(-0.4 to 13) |  | 0.082 | 0.064 |
|  | BMI + Ultrasound |  | 6<br>(-0.4 to 12.4) | 5.9<br>(-0.7 to 12.5) |  | 0.064 | 0.081 |
| **Enhanced Wavelength (EWL)** | Main model | **3.6<br>(1.6 to 5.7)** | **2.8<br>(0.9 to 4.7)** | **3.2<br>(1 to 5.3)** | **<0.001** | **0.004** | **0.003** |
|  | BMI | **4.2<br>(2 to 6.4)** | **3<br>(1.1 to 5)** | **3.5<br>(1.3 to 5.7)** | **<0.001** | **0.002** | **0.002** |
|  | BMI + Joint Count |  | **4.3<br>(2.1 to 6.6)** | **5.3<br>(2.7 to 7.8)** |  | **<0.001** | **<0.001** |
|  | BMI + Ultrasound |  | **4.4<br>(2.2 to 6.6)** | **5.4<br>(2.9 to 7.9)** |  | **<0.001** | **<0.001** |
| **New Zero Crossings (NZC)** | Main model | -3.2<br>(-7.9 to 1.5) | **11.2<br>(5.6 to 16.9)** | **4.7<br>(0.1 to 9.3)** | 0.184 | **<0.001** | **0.046** |
|  | BMI | -2.7<br>(-7.6 to 2.3) | **12<br>(6.2 to 17.8)** | **5.3<br>(0.5 to 10.1)** | 0.289 | **<0.001** | **0.030** |
|  | BMI + Joint Count |  | **9.9<br>(3.2 to 16.6)** | 3.6<br>(-1.9 to 9) |  | **0.004** | 0.203 |
|  | BMI + Ultrasound |  | **10.7<br>(4.1 to 17.4)** | 3<br>(-2.5 to 8.4) |  | **0.002** | 0.283 |
|  | **Extensor** |  |  |  |  |  |  |
| **Root Mean Square (RMS)** | Main model | **1.7<br>(0.4 to 3)** | 0.8<br>(-0.5 to 2.1) | 1.1<br>(-0.1 to 2.2) | **0.010** | 0.249 | 0.085 |
|  | BMI | **1.6<br>(0.2 to 2.9)** | 0.8<br>(-0.6 to 2.1) | 1.1<br>(-0.2 to 2.3) | **0.020** | 0.256 | 0.088 |
|  | BMI + Joint Count |  | 1.3<br>(-0.2 to 2.7) | **1.6<br>(0.2 to 2.9)** |  | 0.099 | **0.021** |
|  | BMI + Ultrasound |  | 1.3<br>(-0.2 to 2.8) | **1.5<br>(0.2 to 2.8)** |  | 0.091 | **0.028** |
| **Extensor** |  |  |  |  |  |  |  |
| **Enhanced Mean Absolute Value (EMAV)** | Main model | **8.2<br>(2.1 to 14.2)** | 3.5<br>(-2.5 to 9.6) | 4.8<br>(-0.9 to 10.5) | **0.008** | 0.253 | 0.096 |
|  | BMI | **7.7<br>(1.4 to 14)** | 3.6<br>(-2.6 to 9.8) | 4.9<br>(-0.9 to 10.7) | **0.016** | 0.260 | 0.098 |
|  | BMI + Joint Count |  | 5.4<br>(-1.4 to 12.3) | **7.2<br>(0.9 to 13.6)** |  | 0.118 | **0.026** |
|  | BMI + Ultrasound |  | 5.6<br>(-1.2 to 12.4) | **6.8<br>(0.5 to 13.2)** |  | 0.107 | **0.034** |
| **Enhanced Wavelength (EWL)** | Main model | **2.3<br>(0 to 4.5)** | **3.9<br>(2 to 5.8)** | **4.9<br>(2.6 to 7.2)** | **0.045** | **<0.001** | **<0.001** |
|  | BMI | **2.4<br>(0.1 to 4.7)** | **4.2<br>(2.2 to 6.2)** | **5.1<br>(2.8 to 7.5)** | **0.039** | **<0.001** | **<0.001** |
|  | BMI + Joint Count |  | **4.1<br>(1.9 to 6.3)** | **5.4<br>(2.8 to 7.9)** |  | **<0.001** | **<0.001** |
|  | BMI + Ultrasound |  | **3.9<br>(1.8 to 6.1)** | **5.1<br>(2.6 to 7.6)** |  | **<0.001** | **<0.001** |
| **New Zero Crossings (NZC)** | Main model | -2.4<br>(-7.8 to 3) | **10.1<br>(4 to 16.1)** | **8.9<br>(3.3 to 14.4)** | 0.389 | **0.001** | **0.002** |
|  | BMI | -2<br>(-7.5 to 3.6) | **10.4<br>(4.2 to 16.6)** | **9.3<br>(3.6 to 15)** | 0.484 | **<0.001** | **0.001** |
|  | BMI + Joint Count |  | **9.3<br>(2.6 to 16.1)** | **7.7<br>(1.4 to 14)** |  | **0.007** | **0.016** |
|  | BMI + Ultrasound |  | **7.5<br>(0.6 to 14.3)** | **7.7<br>(1.5 to 13.9)** |  | **0.033** | **0.016** |
|  | **Flexor and Extensor** |  |  |  |  |  |  |
| **Co-Con-traction Index (CCI)** | Main model | -0.4<br>(-1.7 to 0.8) | **-2.7<br>(-4.1 to -1.4)** | **-1.6<br>(-3 to -0.2)** | 0.485 | **<0.001** | **0.027** |
|  | BMI | -0.6<br>(-1.9 to 0.7) | **-2.9<br>(-4.3 to -1.6)** | **-1.7<br>(-3.1 to -0.2)** | 0.355 | **<0.001** | **0.022** |
|  | BMI + Joint Count |  | **-2<br>(-3.6 to -0.4)** | -0.8<br>(-2.5 to 0.8) |  | **0.017** | 0.335 |
|  | BMI + Ultrasound |  | **-1.7<br>(-3.3 to -0.1)** | -1<br>(-2.7 to 0.6) |  | **0.037** | 0.214 |

BMI, body mass index. Statistically significant associations (p<0.05) are shown in bold.

Higher EMG waveform variability (EWL) was associated with higher grip strength across all groups and for both muscles. In patients with RA and PsA, these positive associations were more pronounced after adjustment for hand inflammation, particularly for the flexor muscle (figure 4, table 3).

In patients with PsA higher frequency of signal polarity changes (NZC) of the flexor muscle was associated with higher grip strength across all models, including after adjustment for hand inflammation (β=10.7 kPa, 95% CI 4.1 to 17.4, p=0.002, BMI + ultrasound-adjusted model). This association differed from that in healthy controls (PsA–control interaction p<0.001). In patients with RA, higher flexor NZC was associated with higher grip strength in the main and BMI-adjusted models (RA-control interaction p<0.05), but these associations were no longer statistically significant after adjustment for hand inflammation. No significant association was identified in healthy controls. For the extensor muscle, higher frequency of signal polarity changes was associated with higher grip strength in both patient groups, including after adjustment for hand inflammation, but not in healthy controls (PsA–control and RA-control interactions, all p<0.05; figure 4, table 3).

Higher flexor–extensor co-contraction (CCI) was associated with lower grip strength in both patient groups in the main and BMI-adjusted models, but not in healthy controls (PsA–control interaction p<0.05). After adjustment for hand inflammation, the negative association persisted in PsA (β=−1.7 kPa, 95% CI −3.3 to −0.1, p=0.037, BMI + ultrasound-adjusted model), but was no longer statistically significant in RA (figure 5, table 3).

**Figure 5.**
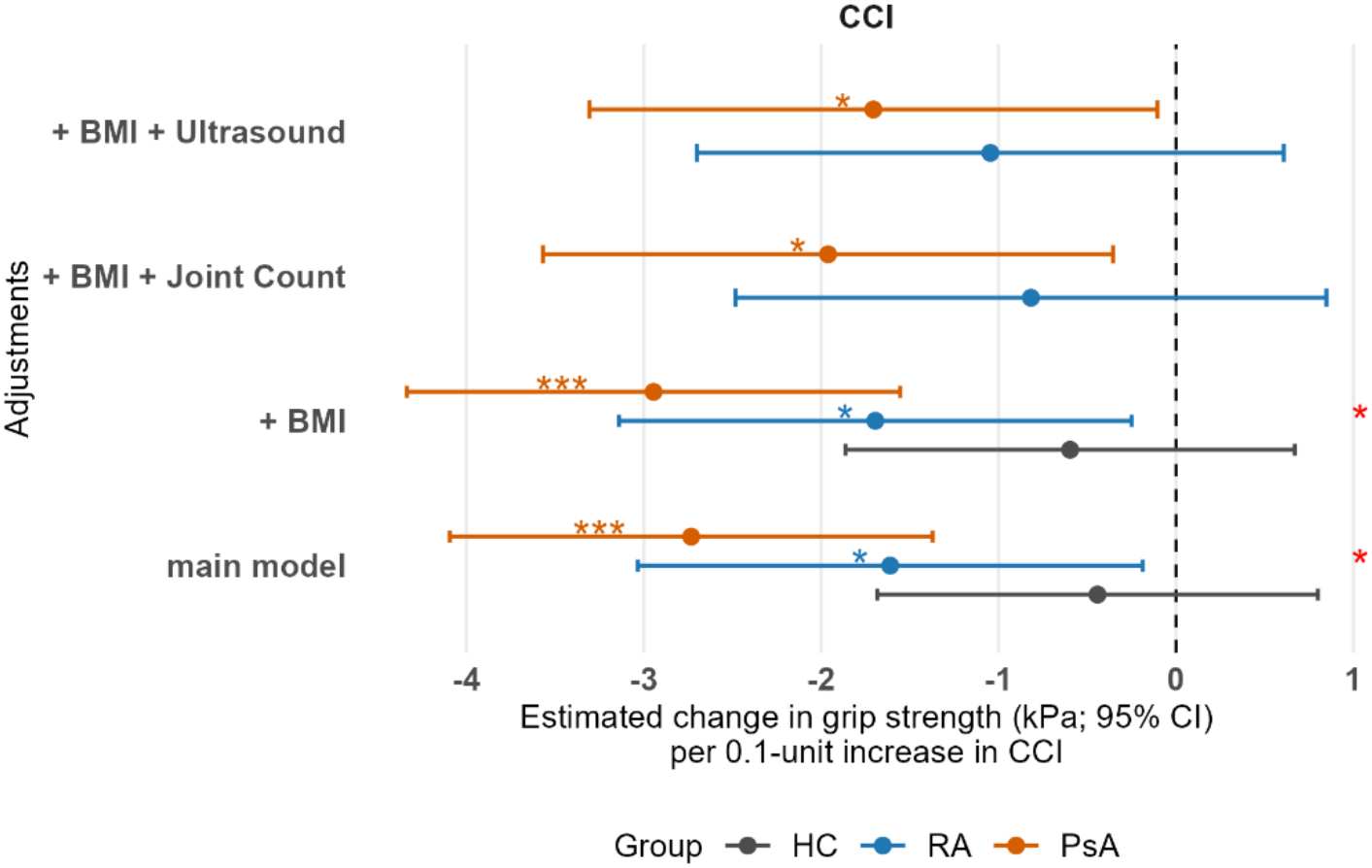
Estimated changes in grip strength (95% confidence intervals) per 0.1-unit increase in the flexor–extensor co-contraction index (CCI), stratified by diagnostic group. Estimates are shown for the main, BMI-adjusted, and additionally hand inflammation-adjusted linear mixed-effects models. Asterisks in the respective group colours indicate statistically significant within-group associations (*p<0.05, **p<0.01, ***p<0.001). Red asterisks indicate statistically significant differences in the association between CCI and grip strength across diagnostic groups (diagnosis × CCI interaction, p<0.05). Rheumatoid arthritis (RA), psoriatic arthritis (PsA), healthy controls (HC).

## Discussion

In this study, we identified disease-specific alterations in the relationship between forearm muscle activity and grip strength in patients with RA and PsA compared with healthy individuals. While higher relative muscle activity was associated with greater grip strength in healthy individuals, these associations were not observed in either patient group before adjustment for hand inflammation. In contrast, a higher frequency of changes in EMG signal polarity was associated with greater grip strength in both flexor and extensor muscles in PsA and RA, but not in healthy individuals. After adjustment for hand inflammation, these associations persisted in both muscles in PsA but only in the extensor muscle in RA. Notably, greater flexor–extensor co-contraction was associated with lower grip strength in both patient groups but not in healthy individuals and persisted in PsA after adjustment for hand inflammation. Together, these findings suggest disease-specific alterations in the relationship between muscle activity and force production that are not fully explained by current hand inflammation, and support assessing muscle function alongside conventional measures of inflammation.

In line with the impaired grip strength observed in this analysis among women with PsA and RA compared with healthy individuals, several EMG-derived variables differed between the groups. The reduced EMG waveform variability found in women with PsA potentially reflects limited capacity to modulate muscle activation and might therefore contribute to their impaired grip strength compared with healthy individuals and patients with RA in this cohort^23,39^. This supports the hypothesis that impaired neuromuscular control, including altered peripheral nerve function, contributes to loss of grip strength, rather than reduced muscle volume or local inflammation alone^17,19,28^. Relative muscle activity variables showed fewer differences between groups but tended to be higher in women with RA than in those with PsA during the same task. This is consistent with previous findings of increased relative muscle activity during functional hand tasks in RA patients^21^ and may reflect compensatory muscle activation to maintain force despite musculoskeletal impairment, whereas women with PsA showed lower relative muscle activity alongside reduced grip strength.

Men with PsA showed a higher frequency of signal polarity changes in the flexor muscle compared with healthy individuals, whereas no other differences in muscle activity or grip strength were observed between groups. This elevated frequency-related EMG variable may reflect compensatory adaptations to maintain force output, consistent with patterns previously observed in patients with myopathy^23^. These findings align with evidence that men experience less functional impairment and may better compensate for disease-related functional deficits compared with women^3,40^. Additionally, cohort-specific differences between men and women, including a lower proportion of men with current hand involvement, lower disease activity in men with PsA, shorter disease duration, and lower pain levels, may have contributed to these findings.

Associations between clinical joint counts, ultrasound measures, and grip strength support previous findings that current hand inflammation is associated with functional impairment^41^. Notably, the pattern of association differed between the two diseases. In RA, grip strength was primarily associated with joint-related inflammation: higher joint Doppler and Grey-Scale scores, reflecting synovial vascularisation and synovial hypertrophy or effusion, were both associated with lower grip strength, as were higher tender joint counts. In contrast, in PsA, reduced grip strength was most consistently associated with tendon involvement, with both tendon Doppler (inflammatory vascularisation) and tendon B-mode scores (morphological tendon changes) showing significant associations, in addition to swollen and tender joint counts. This pattern is in line with the concept of tenosynovitis and enthesitis-related inflammation as hallmark features of PsA^42^, whereas synovitis is the dominant process in RA.

To our knowledge, this is the first study to assess the association between muscle activity and grip strength in patients with RA and PsA across repeated measurements at different force levels and during different grasp types. In healthy individuals, higher EMG waveform variability of both flexor and extensor muscles were associated with greater grip strength, which is consistent with previous findings on muscle activity-based force prediction, and supports its role as variable of effective motor unit recruitment^20,22,43^. Similarly, in patients with PsA and RA, higher EMG waveform variability was consistently associated with greater grip strength^24^. In contrast to healthy individuals, higher relative flexor muscle activity was not associated with greater grip strength in RA and PsA, which may indicate that inflammation-related factors such as pain, impaired motor control, or compensatory recruitment alter the relationship between muscle activity and force output. After adjustment for hand inflammation, this relationship shifted towards the expected positive association, suggesting that part of the variability in surface EMG amplitude may be explained by inflammation.

Higher EMG frequency of signal polarity changes was associated with greater grip strength in PsA and in RA, but not in healthy individuals. These associations persisted after adjustment for current hand inflammation. As force production depends on motor unit recruitment and discharge rate^44^, these findings may indicate altered modulation of muscle activity during force production, potentially reflecting compensatory adaptations in frequency-related activation in inflammatory arthritis, particularly in PsA. In RA, the more pronounced association in the extensor muscle may reflect the tropism of the disease for the extensor tendons^42^.

Higher co-contraction was associated with lower grip strength in patients with RA and PsA, but not in healthy individuals, in whom co-contraction typically enhances joint stability and does not necessarily compromise maximal force production^45^. In patients, greater simultaneous flexor and extensor activity may reduce the efficiency of force production through increased antagonist activation. In RA, this association was attenuated after adjustment for hand inflammation, which may indicate that co-contraction partly reflects an inflammation-related response, possibly mediated by pain. A similar pattern has been described in patients with chronic pain, where increased co-contraction has been interpreted as a protective motor adaptation of the joints^46^. In contrast, the association persisted in PsA, suggesting that altered muscle coordination may be related to impaired grip strength beyond clinically assessed inflammation.

Overall, these findings suggest that impaired hand function in inflammatory arthritis is associated with both current inflammation and alterations in muscle activity. In PsA in particular, reduced EMG waveform variability and the persistent associations of frequency-related muscle activity and co-contraction with grip strength point to disease-specific alterations in neuromuscular function that are not fully explained by current hand inflammation.

These results highlight two important points of consideration. Firstly, the need to investigate disease related neuro/musculoskeletal impairments beyond inflammation, and secondly the need to position the treatment of non-inflammatory aspects of inflammatory arthritis as an integral part of disease management. Rehabilitation approaches targeting neuromuscular function, such as resistance training^47^ and motor control interventions including neuromuscular electrical stimulation^48^, have been shown to improve muscle function and could therefore complement pharmacotherapy. Future studies should determine whether early neuromuscular interventions can prevent long-term disability and whether effective inflammation control is accompanied by normalisation of disease-related muscle activation patterns. Further research is also needed to examine how muscle activation patterns relate to central mechanisms such as corticomuscular interaction, central sensitisation, central pain processing, or fatigue^49,50^.

Limitations of this study include the lack of data on muscle mass and structural joint damage, both of which may influence grip strength and task performance. In addition, there is no universally accepted gold standard for surface EMG normalisation in patients with inflammatory arthritis, which may limit comparability between groups. To minimise the impact of this limitation, we took several steps: Because maximum voluntary contraction tasks may not be feasible in patients with pain, EMG amplitude was normalised to the highest value observed across a standardised set of force-related tasks for all participants, which applied the same reference procedure to everyone. In addition, BMI was included as a covariate to account for differences in body composition, which may affect tissue conductance and thereby confound EMG-derived parameters. Finally, the repeated-measures design across different grasp types supports the consistency of the observed associations between muscle activity and grip strength. To minimise selection bias, all eligible patients attending the outpatient clinic during a three-month recruitment period were invited to participate. Healthy controls were recruited through various community and social networks rather than specific interest groups, such as sports clubs, to minimise the preferential inclusion of physically trained individuals. Nevertheless, potential selection bias related to voluntary participation cannot be excluded.

## Conclusion

In conclusion, our study shows disease-specific alterations in muscle activity and in its association with grip strength in patients with RA and PsA. These findings suggest that impaired hand function in inflammatory arthritis is not solely explained by current inflammation but may also involve altered muscle function. Future studies should investigate to what extent muscle disuse, chronic inflammation and pain-related compensatory mechanisms further contribute to these alterations. Targeting muscle function alongside inflammation control may help to preserve and restore hand function in inflammatory arthritis patients.

## Data Availability

All data produced in the present study are available upon reasonable request to the authors.

## Acknowledgements

The authors thank Doris Herbst for her assistance with data collection; the team of Physical and Rehabilitation Medicine at the Department of Internal Medicine 3, Universitätsklinikum Erlangen, for providing facilities for the study assessments; and all study participants for their participation.

## Contributors

AML, GS and SL conceived the study. BC and SH designed the biomechanical part of the study. BC coordinated the study. BC, SH, SB, AK, IM, GC, FF, VS and GS contributed to data acquisition. BC performed the biomechanical and statistical analyses. VGI and NJJB supervised the biomechanical analyses and interpretation of the results. KT supervised the statistical analyses; and KT, GS and AML supported the interpretation of the results. BC drafted the manuscript. All authors critically reviewed and revised the manuscript, approved the final version and agree to be accountable for all aspects of the work. AML, GS and BC are the guarantors of the study. Artificial intelligence tools (ChatGPT, OpenAI; GPT-6) were used to assist with figure plotting in R and language editing of the manuscript. All study design, statistical analyses, results and their interpretation were performed and verified by the authors, who take full responsibility for the integrity and content of the manuscript.

## Ethics approval

This study involves human participants. The study protocol was approved by the local ethics committee of the Friedrich-Alexander-Universität (FAU) Erlangen-Nürnberg (ethical approval #357_20B) and participants were included after giving written informed consent.

## Data availability statement

All data produced in the present study are available upon reasonable request to the authors.

