## Supplementary Material 1-8 for "Disease-specific alterations in muscle activity during grasping in psoriatic arthritis and rheumatoid arthritis: an electromyographic study"


Coppers et al. (2026)


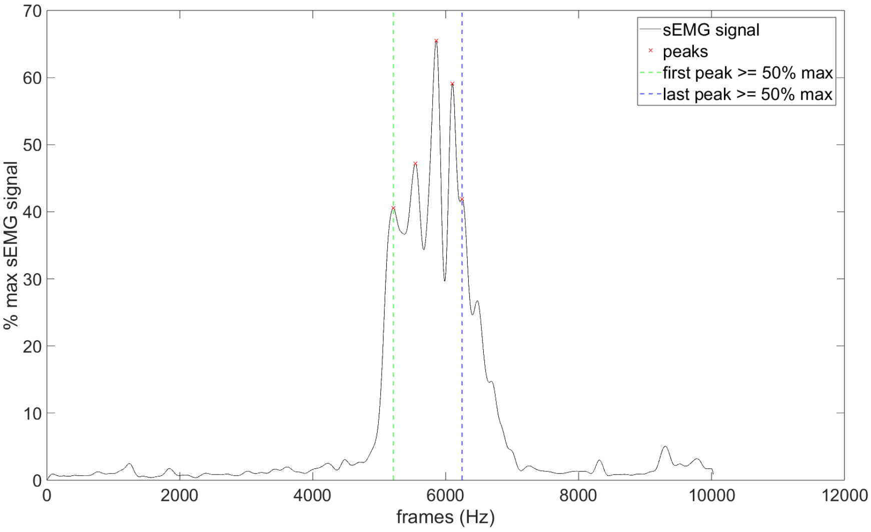


**Figure S1.** Visual example of the method used to define the analysed sEMG signal interval during power and precision grasp tasks.

### Supplementary Material 2

Disease-specific alterations in muscle activity during grasping in psoriatic arthritis and rheumatoid arthritis: an electromyographic study


Coppers et al. (2026)


#### Calculation of surface electromyography variables

- $X = \{x_1, x_2, \ldots, x_L\}$: flexor or extensor signal
- $F = \{f_1, f_2, \ldots, f_L\}$: flexor signal
- $E = \{e_1, e_2, \ldots, e_L\}$: extensor signal
- $L$: number of samples
- Exponent definition:

$$p_i = \begin{cases} 0.75, & 0.2L \leq i \leq 0.8L \\ 0.50, & \text{otherwise} \end{cases}$$

##### Waveform parameters

**1. New Zero Crossing (NZC)**

$$\text{NZC} = \sum_{i=1}^{L-1} \begin{cases} 1, & (x_i > 0 \land x_{i+1} < 0) \\ 1, & (x_i < 0 \land x_{i+1} > 0) \\ 0, & \text{otherwise} \end{cases}$$

**2. Enhanced Wavelength (EWL)**

$$\text{EWL} = \sum_{i=2}^{L} |x_i - x_{i-1}|^{p_i}$$

NZC and EWL were subsequently normalised to the duration of the analysed signal and expressed per 0.1 s and per ms, respectively.

##### Amplitude parameters

**3. Root Mean Square (RMS)**

$$\text{RMS} = \sqrt{\frac{1}{L} \sum_{i=1}^{L} x_i^2}$$

**4. Enhanced Mean Absolute Value (EMAV)**

$$\text{EMAV} = \frac{1}{L} \sum_{i=1}^{L} |x_i|^{p_i}$$

**5. Co-Contraction Index (CCI)**

$$\text{CCI} = \frac{2 \displaystyle\sum_{i=1}^{L} \min(f_i, e_i)}{\displaystyle\sum_{i=1}^{L} f_i + \sum_{i=1}^{L} e_i}$$

### Supplementary Material 3

Disease-specific alterations in muscle activity during grasping in psoriatic arthritis and rheumatoid arthritis: an electromyographic study


Coppers et al. (2026)


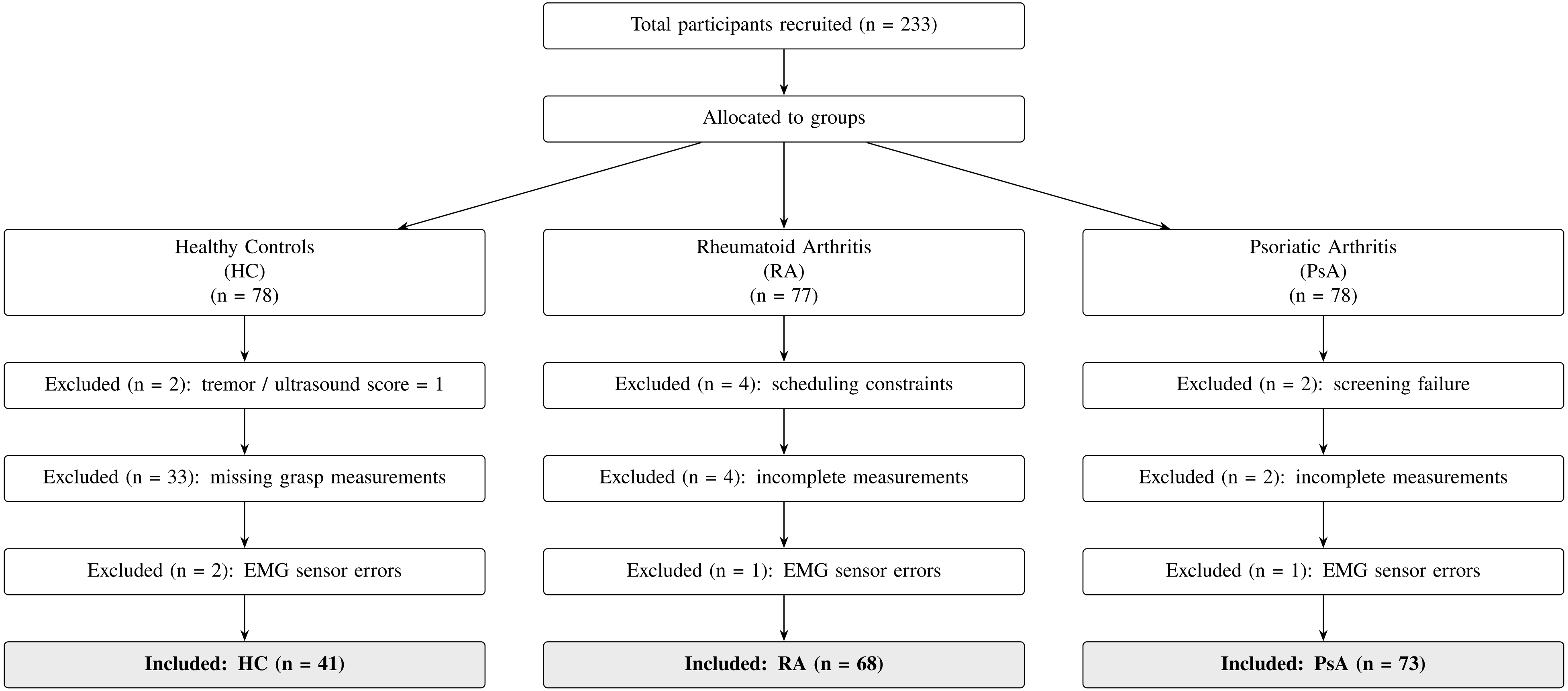


**Figure S3.** Participant flow diagram.

### Supplementary Material 4

Disease-specific alterations in muscle activity during grasping in psoriatic arthritis and rheumatoid arthritis: an electromyographic study

Coppers et al. (2026)

Table S4. Clinical characteristics by group and sex.

| | Women | | | | | Men | | | | |
|---|---|---|---|---|---|---|---|---|---|---|
| **Characteristic** | **Overall N = 105[1]** | **Healthy Controls N = 22[1]** | **Psoriatic Arthritis N = 37[1]** | **Rheumatoid Arthritis N = 46[1]** | **p-value[2]** | **Overall N = 77[1]** | **Healthy Controls N = 19[1]** | **Psoriatic Arthritis N = 36[1]** | **Rheumatoid Arthritis N = 22[1]** | **p-value[2]** |
| **CRP, mg/l** | 6.9 (15.4) | 2.1 (3.9) | 6.6 (4.0) | 9.7 (23.0) | <0.001 | 6.0 (5.0) | 2.8 (2.4) | 7.4 (6.2) | 6.7 (2.3) | <0.001 |
| **ESR, mm/h** | 15.1 (9.2) | - | 15.9 (8.6) | 14.4 (9.8) | 0.3 | 9.8 (8.5) | - | 8.3 (7.0) | 12.1 (10.1) | 0.1 |
| **HAQ-DI, 0–3 units** | 0.6 (0.7) | 0.0 (0.0) | 0.8 (0.7) | 0.7 (0.6) | <0.001 | 0.4 (0.5) | 0.1 (0.1) | 0.3 (0.5) | 0.7 (0.6) | <0.001 |
| **csDMARDs, n (%)** | 41 (50%) | - | 15 (41%) | 26 (58%) | 0.2 | 24 (42%) | - | 14 (40%) | 10 (45%) | 0.8 |
| **tsDMARDs, n (%)** | 19 (23%) | - | 3 (8.1%) | 16 (35%) | 0.004 | 15 (26%) | - | 9 (26%) | 6 (27%) | >0.9 |
| **bDMARDs, n (%)** | 50 (60%) | - | 29 (78%) | 21 (46%) | 0.003 | 36 (63%) | - | 24 (69%) | 12 (55%) | 0.4 |
| **Glucocorticoids, n (%)** | 11 (14%) | - | 4 (11%) | 7 (15%) | 0.7 | 7 (13%) | - | 3 (8.8%) | 4 (18%) | 0.4 |
| **FACIT-Fatigue, 0–52 units** | 38.9 (10.5) | - | - | 38.9 (10.5) | - | 39.0 (11.3) | - | - | 39.0 (11.3) | - |
| **MASES, 0–13 units** | 0.7 (1.6) | - | 0.7 (1.6) | - | - | 0.1 (0.3) | - | 0.1 (0.3) | - | - |
| **PsAID-12, 0–10 units** | 2.8 (1.7) | - | 2.8 (1.7) | - | - | 1.6 (1.7) | - | 1.6 (1.7) | - | - |
| **RAID, 0–10 units** | 2.5 (1.9) | - | - | 2.5 (1.9) | - | 2.4 (1.8) | - | - | 2.4 (1.8) | - |
| **PASI, 0–72 units** | 0.6 (1.2) | - | 0.6 (1.2) | - | - | 0.9 (1.0) | - | 0.9 (1.0) | - | - |
| **RF positiv (>15 IU/mL), n (%)** | 29 (63%) | - | - | 29 (63%) | >0.9 | 13 (59%) | - | - | 13 (59%) | >0.9 |
| **Anti-CCP positive (> 5 U/ml), n (%)** | 29 (63%) | - | - | 29 (63%) | >0.9 | 17 (77%) | - | - | 17 (77%) | >0.9 |

[1]Mean (SD); if not indicated differently; [2]Kruskal-Wallis rank sum test; Pearson's Chi-squared test; Fisher's exact test

CRP = C-reactive protein; ESR = Erythrocyte Sedimentation Rate; HAQ-DI = Health Assessment Questionnaire-Disability Index; csDMARDs, Conventional synthetic Disease-Modifying Anti-Rheumatic Drug; ts, Targeted synthetic; b, Biologica; FACIT = Functional Assessment of Chronic Illness Therapy; MASES = Maastricht Ankylosing Spondylitis Enthesitis Score; PsAID-12 = Psoriatic Arthritis Impact of Disease; RAID = Rheumatoid Arthritis Impact of Disease Score; PASI = Psoriasis Area Severity Index; RF = Rheumatoid Factor; CCP = Cyclic Citrullinated Peptide

### Supplementary Material 5

Disease-specific alterations in muscle activity during grasping in psoriatic arthritis and rheumatoid arthritis: an electromyographic study

Coppers et al. (2026)

Table S5. Ultrasound and tender/swollen joint count scoring of the included hands by patient group and sex.

| | **Women** | | | | **Men** | | | |
|---|---|---|---|---|---|---|---|---|
| **Characteristics** | **Overall<br>N = 83[1]** | **Psoriatic Arthritis<br>N = 37[1]** | **Rheumatoid Arthritis<br>N = 46[1]** | **p-value[2]** | **Overall<br>N = 58[1]** | **Psoriatic Arthritis<br>N = 36[1]** | **Rheumatoid Arthritis<br>N = 22[1]** | **p-value[2]** |
| | **Ultrasound** | | | | | | | |
| **Doppler joints (0-15)** | 0.11 (0.41) | 0.07 (0.24) | 0.15 (0.51) | 0.6 | 0.19 (0.51) | 0.08 (0.37) | 0.37 (0.65) | 0.021 |
| **Grey-Scale joints (0-15)** | 0.61 (1.07) | 0.36 (0.67) | 0.80 (1.28) | 0.2 | 0.65 (1.45) | 0.39 (1.10) | 1.09 (1.84) | 0.049 |
| **Doppler tendons (0-15)** | 0.14 (0.66) | 0.19 (0.74) | 0.11 (0.60) | 0.6 | 0.09 (0.43) | 0.11 (0.52) | 0.05 (0.21) | >0.9 |
| **B-Mode tendons (0-15)** | 0.19 (0.50) | 0.23 (0.58) | 0.15 (0.42) | 0.6 | 0.12 (0.50) | 0.17 (0.61) | 0.05 (0.21) | 0.6 |
| **Ultrasound sum score (0-60)** | 1.05 (1.87) | 0.84 (1.68) | 1.22 (2.01) | 0.5 | 1.05 (2.37) | 0.75 (2.35) | 1.54 (2.37) | 0.057 |
| **Ultrasound active, n (%)** | 35 (42%) | 15 (41%) | 20 (43%) | 0.8 | 13 (22%) | 6 (17%) | 7 (32%) | 0.2 |
| | **Hand Joint Count** | | | | | | | |
| **Tender joints (0-15)** | 0.87 (1.56) | 1.18 (1.95) | 0.61 (1.11) | 0.15 | 0.43 (0.90) | 0.31 (0.67) | 0.64 (1.18) | 0.2 |
| **Swollen joints (0-15)** | 0.15 (0.47) | 0.17 (0.55) | 0.13 (0.40) | 0.8 | 0.17 (0.60) | 0.17 (0.70) | 0.18 (0.40) | 0.4 |
| **Joint Count sum score (0-30)** | 1.01 (1.76) | 1.36 (2.20) | 0.74 (1.25) | 0.2 | 0.61 (1.32) | 0.47 (1.28) | 0.82 (1.40) | 0.2 |
| **Joint Count active, n (%)** | 30 (36%) | 15 (41%) | 15 (33%) | 0.5 | 16 (28%) | 8 (22%) | 8 (36%) | 0.4 |
| **Ultrasound /Joint Count active, n (%)** | 45 (54%) | 18 (49%) | 27 (59%) | 0.4 | 21 (36%) | 11 (31%) | 10 (45%) | 0.3 |

[1]Mean (SD); if not indicated differently, [2]Wilcoxon rank sum exact test; Fisher's exact test

### Supplementary Material 6

Disease-specific alterations in muscle activity during grasping in psoriatic arthritis and rheumatoid arthritis: an electromyographic study

Coppers et al. (2026)

Table S6. Number of participants with available data (n) for clinical and participant characteristics by group and sex.

| | **Women** | | | | **Men** | | | |
|---|---|---|---|---|---|---|---|---|
| | **Overall** | **Healthy Controls** | **Psoriatic Arthritis** | **Rheumatoid Arthritis** | **Overall** | **Healthy Controls** | **Psoriatic Arthritis** | **Rheumatoid Arthritis** |
| **Total** | **N = 105** | **N = 22** | **N = 37** | **N = 46** | **N = 77** | **N = 19** | **N = 36** | **N = 22** |
| Age | 105 | 22 | 37 | 46 | 77 | 19 | 36 | 22 |
| Menopause | 100 | 21 | 34 | 45 | NA | NA | NA | NA |
| DAS28 CRP | 46 | NA | NA | 46 | 21 | NA | NA | 21 |
| DAPSA | 37 | NA | 37 | NA | 36 | NA | 36 | NA |
| Disease duration | 25 | NA | 9 | 16 | 17 | NA | 11 | 6 |
| Alcohol Intake | 99 | 21 | 33 | 45 | 70 | 18 | 34 | 18 |
| Smoking | 100 | 21 | 34 | 45 | 70 | 18 | 34 | 18 |
| Regular Sports | 99 | 21 | 34 | 44 | 70 | 18 | 34 | 18 |
| Body Mass Index | 102 | 21 | 35 | 46 | 74 | 18 | 35 | 21 |
| Tender Joint Count 78 | 104 | 22 | 37 | 45 | 75 | 18 | 36 | 21 |
| Swollen Joint Count 76 | 104 | 22 | 37 | 45 | 75 | 18 | 36 | 21 |
| Morning stiffness | 82 | NA | 37 | 45 | 64 | NA | 36 | 21 |
| VAS pain | 98 | 15 | 37 | 46 | 64 | 7 | 36 | 21 |
| VAS global | 97 | 15 | 37 | 45 | 64 | 7 | 36 | 21 |
| HAQ-DI | 97 | 22 | 32 | 43 | 73 | 19 | 34 | 20 |
| csDMARDs | 82 | NA | 37 | 45 | 57 | NA | 35 | 22 |
| tsDMARDs | 83 | NA | 37 | 46 | 57 | NA | 35 | 22 |
| bDMARDs | 83 | NA | 37 | 46 | 57 | NA | 35 | 22 |
| Glucocorticoids | 81 | NA | 35 | 46 | 56 | NA | 34 | 22 |
| FACIT-Fatigue | 43 | NA | NA | 43 | 20 | NA | NA | 20 |
| MASES | 29 | NA | 29 | NA | 27 | NA | 27 | NA |
| PsAID-12 | 31 | NA | 31 | NA | 33 | NA | 33 | NA |
| RAID | 42 | NA | NA | 42 | 20 | NA | NA | 20 |
| PASI | 29 | NA | 29 | NA | 28 | NA | 28 | NA |
| RF positiv (>15 IU/mL) | 46 | NA | NA | 46 | 22 | NA | NA | 22 |
| Anti-CCP positive (> 5 U/ml) | 46 | NA | NA | 46 | 22 | NA | NA | 22 |

| | Women | | | | Men | | | |
|---|---|---|---|---|---|---|---|---|
| | **Overall** | **Healthy Controls** | **Psoriatic Arthritis** | **Rheumatoid Arthritis** | **Overall** | **Healthy Controls** | **Psoriatic Arthritis** | **Rheumatoid Arthritis** |
| **Total** | **N = 105** | **N = 22** | **N = 37** | **N = 46** | **N = 77** | **N = 19** | **N = 36** | **N = 22** |
| Doppler joints | 83 | NA | 37 | 46 | 58 | NA | 36 | 22 |
| Grey-Scale joints | 83 | NA | 37 | 46 | 58 | NA | 36 | 22 |
| Doppler tendons | 83 | NA | 37 | 46 | 58 | NA | 36 | 22 |
| B-Mode tendons | 83 | NA | 37 | 46 | 58 | NA | 36 | 22 |
| Ultrasound sum score | 83 | NA | 37 | 46 | 58 | NA | 36 | 22 |
| Ultrasound active | 83 | NA | 37 | 46 | 58 | NA | 36 | 22 |
| Tender joints | 83 | NA | 37 | 46 | 58 | NA | 36 | 22 |
| Swollen joints | 83 | NA | 37 | 46 | 58 | NA | 36 | 22 |
| Joint Count sum score | 83 | NA | 37 | 46 | 58 | NA | 36 | 22 |
| Joint Count active | 83 | NA | 37 | 46 | 58 | NA | 36 | 22 |
| Ultrasound /Joint Count active | 83 | NA | 37 | 46 | 58 | NA | 36 | 22 |

Values represent the number of non-missing observations per subgroup.

DAS28 = Disease Activity Score 28; DAPSA = Disease Activity in Psoriatic Arthritis; VAS = Visual Analogue Scale, CRP = C-reactive protein; ESR = Erythrocyte Sedimentation Rate; HAQ-DI = Health Assessment Questionnaire-Disability Index; csDMARDs, Conventional synthetic Disease-Modifying Anti-Rheumatic Drug; ts, Targeted synthetic; b, Biologica; FACIT = Functional Assessment of Chronic Illness Therapy; MASES = Maastricht Ankylosing Spondylitis Enthesitis Score; PsAID-12 = Psoriatic Arthritis Impact of Disease; RAID = Rheumatoid Arthritis Impact of Disease Score; PASI = Psoriasis Area Severity Index; RF = Rheumatoid Factor; CCP = Cyclic Citrullinated Peptide

### Supplementary Material 7

Disease-specific alterations in muscle activity during grasping in psoriatic arthritis and rheumatoid arthritis: an electromyographic study

Coppers et al. (2026)

Table S7. Availability of grip strength and electromyography (EMG) measurements by group, sex, grasp, hand and trial.

| | | | | **Women** | | | **Men** | | |
|---|---|---|---|---|---|---|---|---|---|
| **Grasp** | **Hand** | **Trial** | **Measurement** | **Healthy Controls** | **Psoriatic Arthritis** | **Rheumatoid Arthritis** | **Healthy Controls** | **Psoriatic Arthritis** | **Rheumatoid Arthritis** |
| Power Grasp | Right | 1 | Grip strength | 22/22 | 25/25 | 33/33 | 17/17 | 31/31 | 14/14 |
| | | | FDS EMG | 22/22 | 18/25 | 27/33 | 14/17 | 24/31 | 10/14 |
| | | | EDS EMG | 21/22 | 19/25 | 32/33 | 16/17 | 28/31 | 10/14 |
| | | 2 | Grip strength | 22/22 | 25/25 | 32/32 | 16/16 | 31/31 | 11/11 |
| | | | FDS EMG | 20/22 | 16/25 | 29/32 | 14/16 | 24/31 | 8/11 |
| | | | EDS EMG | 21/22 | 19/25 | 31/32 | 15/16 | 27/31 | 7/11 |
| Power Grasp | Left | 1 | Grip strength | 21/21 | 13/13 | 13/13 | 13/13 | 5/5 | 8/8 |
| | | | FDS EMG | 21/21 | 11/13 | 12/13 | 13/13 | 5/5 | 7/8 |
| | | | EDS EMG | 20/21 | 13/13 | 13/13 | 13/13 | 5/5 | 7/8 |
| | | 2 | Grip strength | 21/21 | 13/13 | 12/12 | 13/13 | 5/5 | 7/7 |
| | | | FDS EMG | 21/21 | 13/13 | 10/12 | 11/13 | 5/5 | 7/7 |
| | | | EDS EMG | 19/21 | 13/13 | 12/12 | 13/13 | 5/5 | 6/7 |
| Precision Grasp | Right | 1 | Grip strength | 22/22 | 25/25 | 33/33 | 17/17 | 31/31 | 15/15 |
| | | | FDS EMG | 20/22 | 17/25 | 25/33 | 13/17 | 21/31 | 7/15 |
| | | | EDS EMG | 20/22 | 20/25 | 32/33 | 15/17 | 26/31 | 10/15 |
| | | 2 | Grip strength | 22/22 | 24/24 | 32/32 | 16/16 | 31/31 | 10/10 |
| | | | FDS EMG | 18/22 | 17/24 | 26/32 | 15/16 | 22/31 | 5/10 |
| | | | EDS EMG | 20/22 | 19/24 | 29/32 | 14/16 | 27/31 | 7/10 |
| Precision Grasp | Left | 1 | Grip strength | 21/21 | 13/13 | 12/12 | 13/13 | 5/5 | 7/7 |
| | | | FDS EMG | 21/21 | 10/13 | 10/12 | 10/13 | 3/5 | 7/7 |
| | | | EDS EMG | 20/21 | 13/13 | 12/12 | 13/13 | 5/5 | 6/7 |
| | | 2 | Grip strength | 21/21 | 13/13 | 13/13 | 12/12 | 5/5 | 7/7 |
| | | | FDS EMG | 19/21 | 10/13 | 11/13 | 10/12 | 3/5 | 7/7 |
| | | | EDS EMG | 18/21 | 13/13 | 13/13 | 12/12 | 5/5 | 6/7 |

Values represent available EMG observations by muscle relative to performed grip strength measurements (n/N). FDS: flexor digitorum superficialis; EDS: extensor digitorum superficialis.

### Supplementary Material 8

Disease-specific alterations in muscle activity during grasping in psoriatic arthritis and rheumatoid arthritis: an electromyographic study

Coppers et al. (2026)

Table S8. Unadjusted raw means (95% confidence interval) for electromyography-derived variables and grip strength by group and sex.

| Grasp | Muscle | Parameter | Healthy Controls | Psoriatic Arthritis | Rheumatoid Arthritis |
|---|---|---|---|---|---|
| | | | | **Women** | |
| Power Grasp | Flexor | RMS (% max) | 53 (49 to 57) | 53 (47 to 58) | 59 (55 to 64) |
| | | EMAV (% max) | 15 (14 to 15) | 14 (13 to 15) | 16 (15 to 17) |
| | | EWL (mV/ms) | 29 (26 to 32) | 20 (16 to 24) | 27 (24 to 31) |
| | | NZC/0.1 s | 22 (21 to 23) | 22 (21 to 24) | 22 (21 to 24) |
| | | Duration EMG (s) | 1.8 (1.5 to 2.1) | 1.6 (1.2 to 1.9) | 1.8 (1.4 to 2.1) |
| | Extensor | RMS (% max) | 53 (50 to 57) | 48 (44 to 53) | 53 (48 to 57) |
| | | EMAV (% max) | 15 (14 to 15) | 13 (13 to 14) | 14 (13 to 15) |
| | | EWL (mV/ms) | 33 (30 to 37) | 24 (21 to 27) | 28 (25 to 32) |
| | | NZC/0.1 s | 25 (24 to 26) | 25 (23 to 26) | 26 (24 to 27) |
| | | Duration EMG (s) | 1.9 (1.6 to 2.2) | 1.9 (1.5 to 2.4) | 1.9 (1.6 to 2.3) |
| | | Co-contraction index | 0.8 (0.8 to 0.9) | 0.8 (0.8 to 0.8) | 0.8 (0.8 to 0.9) |
| | | Grip strength (kPa) | 76 (72 to 80) | 56 (49 to 63) | 65 (58 to 71) |
| Precision Grasp | Flexor | RMS (% max) | 28 (23 to 34) | 21 (17 to 25) | 21 (18 to 24) |
| | | EMAV (% max) | 9 (8 to 10) | 7 (6 to 8) | 8 (7 to 8) |
| | | EWL (mV/ms) | 18 (15 to 21) | 10 (9 to 11) | 13 (12 to 15) |
| | | NZC/0.1 s | 25 (23 to 26) | 26 (25 to 28) | 27 (25 to 29) |
| | | Duration EMG (s) | 2.3 (1.9 to 2.7) | 2.1 (1.6 to 2.6) | 2.1 (1.7 to 2.6) |
| | Extensor | RMS (% max) | 42 (37 to 46) | 36 (32 to 40) | 41 (36 to 46) |
| | | EMAV (% max) | 12 (11 to 13) | 11 (10 to 12) | 12 (11 to 13) |
| | | EWL (mV/ms) | 28 (25 to 30) | 21 (18 to 24) | 25 (23 to 28) |
| | | NZC/0.1 s | 27 (26 to 29) | 27 (26 to 29) | 29 (28 to 30) |
| | | Duration EMG (s) | 2.3 (1.9 to 2.7) | 2.4 (1.9 to 3) | 2.3 (1.8 to 2.7) |
| | | Co-contraction index | 0.7 (0.6 to 0.8) | 0.6 (0.6 to 0.7) | 0.6 (0.6 to 0.7) |
| | | Grip strength (kPa) | 33 (30 to 36) | 29 (26 to 33) | 30 (26 to 33) |
| | | | | **Men** | |
| Power Grasp | Flexor | RMS (% max) | 52 (46 to 58) | 57 (51 to 62) | 50 (44 to 57) |
| | | EMAV (% max) | 14 (13 to 16) | 15 (14 to 16) | 14 (12 to 15) |
| | | EWL (mV/ms) | 27 (23 to 32) | 35 (29 to 40) | 26 (19 to 32) |
| | | NZC/0.1 s | 21 (20 to 22) | 23 (22 to 24) | 23 (21 to 25) |
| | | Duration EMG (s) | 1.3 (1.1 to 1.5) | 1.4 (1.1 to 1.7) | 1.6 (1.1 to 2.1) |
| | Extensor | RMS (% max) | 45 (40 to 50) | 45 (40 to 50) | 41 (33 to 48) |
| | | EMAV (% max) | 13 (12 to 14) | 13 (12 to 14) | 12 (10 to 13) |
| | | EWL (mV/ms) | 31 (28 to 35) | 33 (28 to 39) | 26 (21 to 32) |

| **Grasp** | **Muscle** | **Parameter** | **Healthy Controls** | **Psoriatic Arthritis** | **Rheumatoid Arthritis** |
| --- | --- | --- | --- | --- | --- |
| | | | | **Men** | |
| | | NZC/0.1 s | 27 (25 to 29) | 26 (24 to 27) | 26 (24 to 28) |
| | | Duration EMG (s) | 1.4 (1.2 to 1.6) | 1.7 (1.1 to 2.3) | 1.6 (1.2 to 2.1) |
| | | Co-contraction index | 0.8 (0.8 to 0.8) | 0.8 (0.7 to 0.8) | 0.7 (0.7 to 0.8) |
| | | Grip strength (kPa) | 100 (93 to 107) | 100 (89 to 112) | 87 (71 to 103) |
| Precision Grasp | Flexor | RMS (% max) | 33 (26 to 39) | 28 (21 to 35) | 28 (20 to 37) |
| | | EMAV (% max) | 10 (9 to 12) | 9 (7 to 10) | 9 (7 to 11) |
| | | EWL (mV/ms) | 19 (16 to 22) | 18 (14 to 22) | 17 (12 to 22) |
| | | NZC/0.1 s | 25 (23 to 28) | 26 (24 to 27) | 27 (25 to 30) |
| | | Duration EMG (s) | 1.2 (1 to 1.4) | 1.6 (1.2 to 2) | 1.4 (1.1 to 1.8) |
| | Extensor | RMS (% max) | 37 (31 to 43) | 34 (30 to 39) | 33 (27 to 39) |
| | | EMAV (% max) | 11 (10 to 12) | 11 (10 to 12) | 10 (9 to 12) |
| | | EWL (mV/ms) | 27 (22 to 31) | 27 (23 to 31) | 25 (20 to 30) |
| | | NZC/0.1 s | 28 (26 to 29) | 27 (26 to 29) | 28 (25 to 30) |
| | | Duration EMG (s) | 1.6 (1.3 to 2) | 2 (1.6 to 2.5) | 1.9 (1.4 to 2.5) |
| | | Co-contraction index | 0.7 (0.6 to 0.8) | 0.7 (0.6 to 0.8) | 0.7 (0.6 to 0.8) |
| | | Grip strength (kPa) | 45 (41 to 48) | 48 (44 to 51) | 41 (35 to 46) |

RMS = Root mean square; EMAV = Enhanced mean absolute value; EWL = Enhanced Wavelength; NZC = New zero crossings
